# Spatiotemporal reorganization of the non-tumoral microenvironment is linked to steatotic liver disease-related hepatocellular carcinoma

**DOI:** 10.64898/2026.12.02.26368730

**Authors:** Simon Haefliger, Sarp Uzun, Carl Zinner, Christine Bernsmeier, Markus H. Heim, Nikolai Bendik, David Semela, Wolfram Jochum, Colm J. O’Rourke, Jesper B. Andersen, Natalie de Souza, Bernd Bodenmiller, Matthias S. Matter

**Affiliations:** Department of Quantitative Biomedicine, University of Zurich, Zurich, Switzerland; Institute for Molecular Health Sciences, ETH Zurich, Zurich, Switzerland; Life Science Zurich Graduate School, ETH and University of Zurich, Zurich, Switzerland; Institute of Medical Genetics and Pathology, University Hospital of Basel, University of Basel, Basel, Switzerland; Navignostics AG, Horgen, Switzerland; Department of Biomedicine, University of Basel, Basel, Switzerland; Division of Hepatology and Gastroenterology, University Hospital of Basel, Basel, Switzerland; Division of Gastroenterology, Kantonsspital St. Gallen, St. Gallen, Switzerland; Institute of Pathology, Kantonsspital St. Gallen, St. Gallen, Switzerland; Biotech Research and Innovation Centre (BRIC), Department of Health and Medical Sciences, University of Copenhagen, Copenhagen, Denmark

**Keywords:** Alcohol-associated liver disease, bulk transcriptomics, metabolic dysfunction-associated steatotic liver disease, hepatocellular carcinoma, steatotic liver disease, spatial proteomics

## Abstract

**Background and Aim:** Steatotic liver disease (SLD) can progress to SLD-related hepatocellular carcinoma (SLD-HCC). Although immune cells have been linked to SLD-HCC, their spatial changes over time in liver tissue progressing to HCC are not well understood. Therefore, we performed a spatiotemporal characterization of severely fibrotic or cirrhotic liver tissue of patients developing SLD-HCC.

**Methods:** Non-tumoral formalin-fixed and paraffin-embedded (FFPE) liver biopsies from SLD-HCC patients (n=20) were analyzed retrospectively at two time points, before and after HCC development. A matched cohort of patients with SLD-related severe fibrosis or cirrhosis (n=17) that did not develop HCC within two sequential liver biopsies was established as a control. Bulk RNA sequencing and single-cell multiplex immunofluorescence were used to study spatial and temporal changes in both cohorts.

**Results:** Transcriptomic profiling revealed alterations in metabolic pathways in both cohorts over time, while the overall composition of immune cells remained largely unchanged, a pattern shared with an independent viral hepatitis cohort. Single-cell multiplex imaging showed a largely stable immune microenvironment over time in both cohorts, in terms of immune cell subtype abundance and compartment-specific cellular neighborhoods. However, immune cells in the HCC cohort showed reduced co-localization, fewer contacts with other immune cells, and less aggregation over time, particularly within the liver lobule; changes in the control cohort were smaller and non-significant. In the independent viral hepatitis cohort, the immune microenvironment remained largely stable over time; reduced immune cell co-localization was also observed in the HCC arm, although this change did not reach statistical significance.

**Conclusions:** We generated an in-depth spatiotemporal cell map in non-tumoral tissue from patients developing SLD-HCC. This demonstrated a spatial disassembly of the immune microenvironment, which was not observed in patients remaining tumor-free.

**IMPACT AND IMPLICATIONS:** Steatotic liver disease (SLD) is the most common chronic liver disease and can progress to SLD-related hepatocellular carcinoma (SLD-HCC). The existing body of research on SLD and SLD-HCC has been largely restricted to cross-sectional study designs or mouse models. In this study, we performed the first large-scale spatiotemporal analysis of non-tumoral cirrhotic tissue from patients with SLD. Our analysis revealed that the non-tumoral immune microenvironment is spatially reorganized during progression to SLD-HCC while its cellular composition stays largely intact. These results indicate that the architecture of immune cells in non-tumoral cirrhotic tissue, rather than their abundance, is associated with the pathogenesis of SLD-HCC, and they highlight the potential of spatial immune patterns as a biomarker for disease progression.

## INTRODUCTION

Hepatocellular carcinoma (HCC) is the third leading cause of cancer-related mortality globally, with a rapidly rising incidence in both the United States and Europe.^1^ Approximately 80–90% of HCCs arise in the context of chronic liver disease, driven predominantly by chronic infection with HBV or HCV, alcohol-related liver disease (ALD), or metabolic dysfunction-associated steatohepatitis (MASH).^2^ The latter two conditions are the most prevalent causes of chronic liver disease, together representing a spectrum of steatotic liver disease (SLD). Over time, chronic liver disease can progress to fibrosis and cirrhosis, rendering these conditions not only significant risk factors but also common prerequisites for the development of HCC.^2,3^ However, not all patients with chronic liver disease and cirrhosis advance to HCC. Many remain tumor-free for prolonged periods, or even for their entire lives. Estimates of the annual HCC incidence rate were 1.71% in patients with cured HCV, 1.32% in patients with alcoholic liver disease, and 1.24% in patients with MASH.^4^

The precise mechanisms that distinguish cirrhotic patients who develop HCC from those who remain tumor-free are complex and not fully understood. It is hypothesized that a delicate balance between tumor-promoting and anti-tumorigenic factors within the liver microenvironment governs the initiation of tumorigenesis.^5^ Recent studies showed that the expansion of CXCR6+ PD-1+ CD8+ T cells can aggravate MASH by inducing direct killing of hepatocytes, therefore promoting HCC.^6,7^ Alterations in CD4+ T-cells have also been implicated in disease progression. Free fatty acid accumulation induced selective loss of intrahepatic CD4+ T lymphocytes, which in turn increased HCC development.^8^ In contrast, the expansion of intrahepatic regulatory T cells (Tregs) in MASH livers promoted an immunosuppressive microenvironment and contributed to carcinogenesis in MASH.^9^ Similarly, myeloid-derived suppressor cells (MDSCs) and tumor-associated macrophages (TAMs) expressing PD-L1 were shown to be near PD-1 CD8+ T cells, thereby contributing to T cell exhaustion facilitating SLD-HCC development.^10^ These findings underscore the central role of immune dysregulation in the pathogenesis of SLD-HCC. Yet, a major limitation in the field remains the absence of comprehensive longitudinal studies - an essential requirement for capturing dynamic, intra-patient changes in the immune microenvironment during HCC progression.

To address this, we conducted a longitudinal study of severely fibrotic or cirrhotic liver tissue in SLD-patients. We compared a cohort that developed HCC from another that remained tumor-free. We focused on ALD and MASH related HCC, since these conditions share many common pathophysiological and clinical features with distinct molecular and immune characteristics compared to other causes of HCC.^11^ Our approach enabled us to systematically explore the temporal dynamics and evolution of immune ecosystems in SLD-related fibrotic and cirrhotic livers. Employing a combination of bulk RNA transcriptome analysis and highly multiplex imaging, we generated the first comprehensive spatial and temporal map of the immune microenvironment and its longitudinal changes within non-tumoral liver tissue of SLD-HCC patients.

## RESULTS

### Design of a cohort to investigate changes in SLD leading to HCC

We established an FFPE collection of non-tumoral fine-needle liver biopsy samples from patients with SLD-HCC (n=20) at two time points, before (B1) and after (B2) HCC development (**Figure 1A**). All patients had severe fibrosis (F3) or cirrhosis (F4) at B1 and B2, except for one patient at B1. The B2 samples from the HCC cohort were collected several centimeters away from the tumor margin. As a control cohort, we collected two sequential fine-needle liver biopsies (B1 and B2) from patients with steatohepatitis-driven cirrhosis (n=17) and proven to be tumor-free by radiological examination at B2. Again, all patients had severe fibrosis (F3) or cirrhosis (F4) at both time points, except for one patient at B1. No major significant differences in patient age, gender, or the time interval between B1 and B2 were observed between cohorts (**Figure 1B-C**). In addition, key clinical parameters indicating the severity of liver damage such as serum levels of aspartate aminotransferase (AST), alanine aminotransferase (ALT), albumin, and bilirubin, as well as Child-Pugh scores and MELD scores, were similar in both cohorts (**Figure 1C, Supplementary Tables 1-3**). Overall, clinical parameters, including serum values, were comparable between the HCC and control cohort at B1 and B2, allowing for the specific analysis of longitudinal changes contributing to HCC development. For this, we performed whole transcriptome profiling and PhenoCycler-Fusion mIF staining in both cohorts (**Figure 1A**).

**FIGURE 1.**
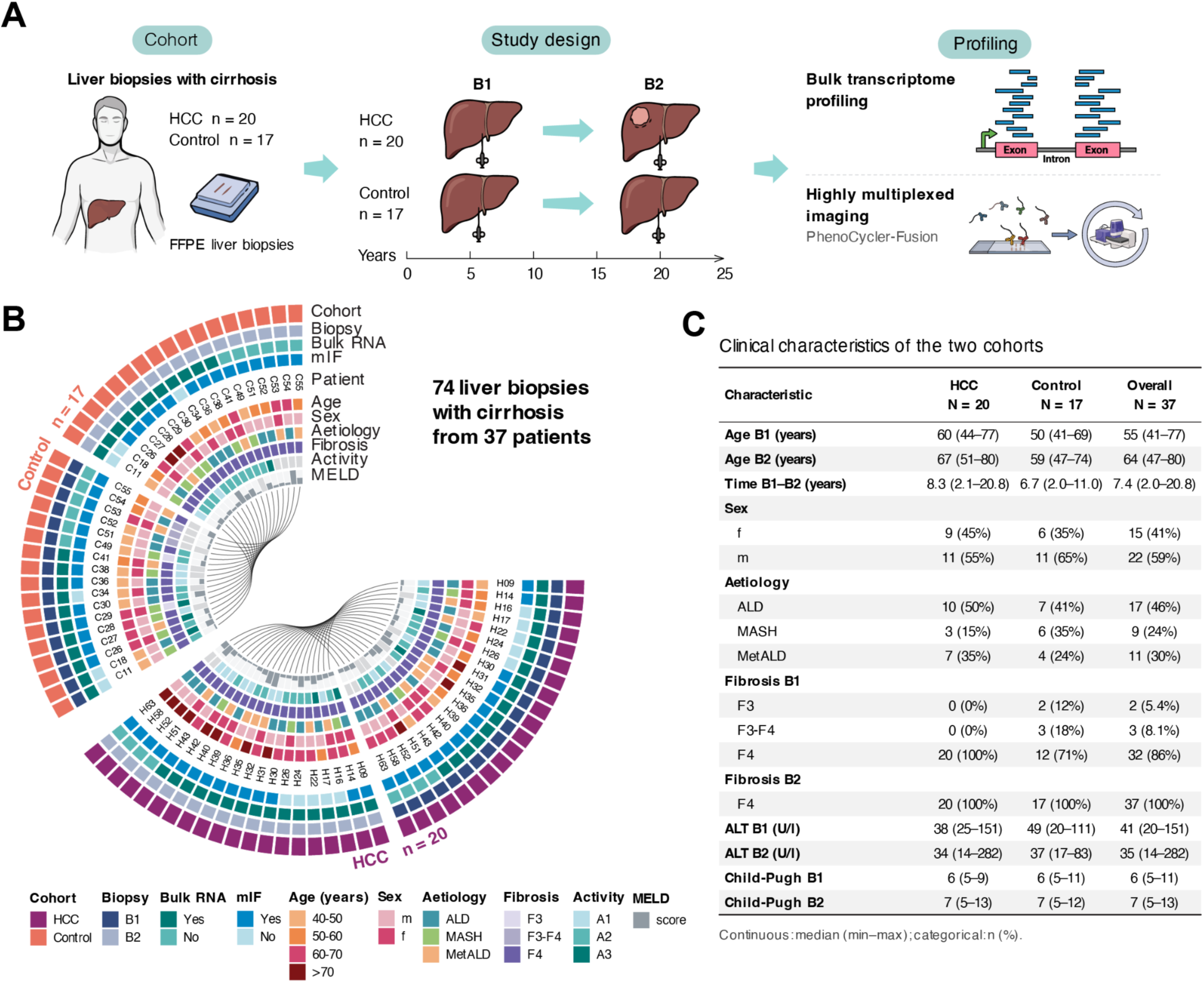
Overview of the cohorts and study design. **(A)** Schematic of study design and project workflow. The study includes non-tumoral fibrotic/cirrhotic liver biopsy tissues from the HCC and control cohorts at two time points. Tissue samples were used for bulk whole transcriptome profiling and mIF. **(B)** Circos plot with clinical and technical annotation of the 74 liver biopsies from the 37 cirrhotic patients. Each patient contributes two sectors, one per biopsy. Eleven rings run from the outside inwards: cohort, biopsy time point, availability of bulk RNA and of mIF data, patient identifier, age, sex, etiology, fibrosis stage, and activity grade. MELD score with bar height scaled to the observed range (6–22) and pale cells mark missing values (n = 11). **(C)** Table with clinical characteristics of the two cohorts, given as median (minimum–maximum) for continuous and n (%) for categorical variables. The HCC cohort developed HCC after a median of 8.3 years (2.1–20.8), whereas the control cohort remained tumor-free over a median of 6.7 years (2.0–11.0). Statistical test: Wilcoxon rank-sum or Fisher exact test, Benjamini–Hochberg adjusted.

### Longitudinal transcriptomic and inferred immune cell profiles are similar between cohort groups

First, we performed whole transcriptome profiling on non-tumoral, mostly cirrhotic tissues from patient samples that passed quality checks (n = 16 for the HCC and n = 11 for the control cohort) **(Figure 2A, Supplementary Table 2**). Principal component analysis (PCA) showed similar transcriptomic profiles across both cohorts and at both time points (**Figure 2B**). Likewise, correlation analysis confirmed the similarity of the global transcriptome profile across all samples (**Figure 2C**). PCA also yielded similar profiles when performed separately for each cohort (**Figure 2D**). Paired differential gene expression (DGE) analysis identified 290 significantly upregulated genes at B1 and 211 genes at B2 in the HCC cohort (**Supplementary Table 4**). In the control cohort, 13 genes were upregulated at B1 and 16 genes at B2 (**Supplementary Table 5)**. Interestingly, gene set enrichment analysis (GSEA) showed that similar pathways were enriched at B1 compared to B2 in both cohorts (**Figure 2E-F)**. These included xenobiotic metabolism, adipogenesis, bile acid metabolism, and fatty acid metabolism, all of which are associated with basal liver metabolism. This suggests a progressive decline in metabolic function of the liver over time in both cohorts. Further, we inferred immune cell fractions by deconvolution of the transcriptomic data using Microenvironment Cell Populations (MCP) counter algorithm.^15,16^ Hierarchical clustering of the inferred immune cell fractions showed no evident segregation by time point or cohort (**Figure 2G**). Paired comparisons of inferred immune-cell abundances showed longitudinal enrichment of B cells in the HCC cohort, with no other statistically significant trends observed (**Figure 2H**).

**FIGURE 2.**
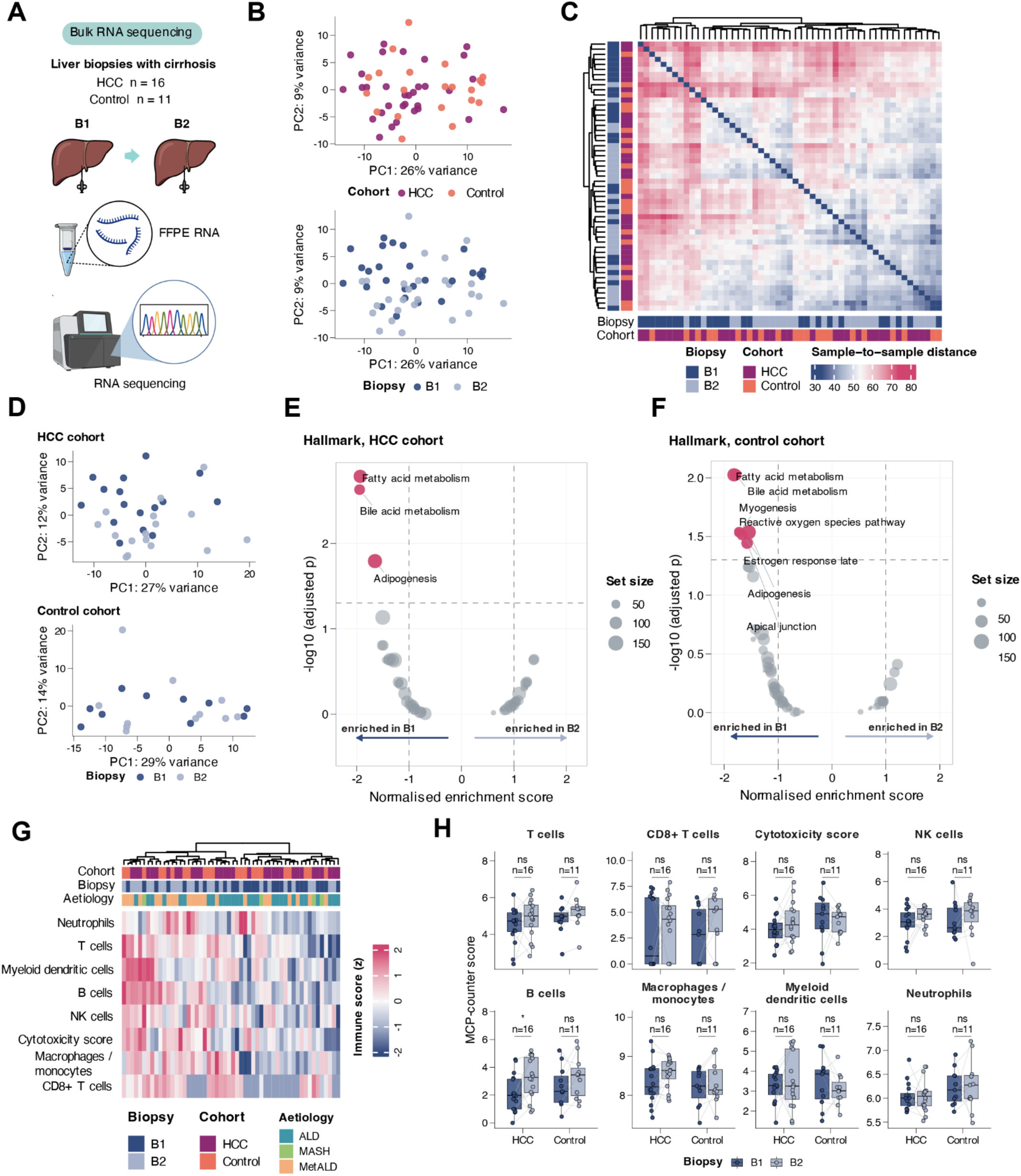
Transcriptomic analysis showed similar immune cell distribution between the HCC and the control cohort. **(A)** Schematic illustration of bulk RNA transcriptome profiling in the HCC and the control cohort. **(B)** PCA of the transcriptome profiles in both cohorts (top) and at both time points (bottom). **(C)** Heatmap of sample-to-sample distance of transcriptome profiles in both cohorts at both time points. **(D)** PCA of the transcriptome profiles in the HCC (top) and the control (bottom) cohort. **(E, F)** GSEA using the Hallmark gene sets between B1 and B2 in the HCC (E) and control (F) cohort. X-axis: Enrichment score; y-axis: -log₁₀ adjusted p-value (dashed lines). Gene sets significantly enriched (FDR-adjusted p < 0.05) in either B2 or B1 are annotated. **(G)** Heatmap showing unsupervised hierarchical clustering with the MCP counter score. The heatmap shows the z-score for each immune cell type. **(H)** Boxplots with MCP counter score comparison between B1 and B2 in both cohorts. Statistical test: Wilcoxon signed-rank test. Legend: ns > 0.05; ∗p <0.05. Benjamini–Hochberg adjusted p values.

Overall, longitudinal transcriptomics analysis did not indicate major changes in immune cell abundances within severely fibrotic or cirrhotic liver tissue in patients with or without HCC development. It also showed a reduction in metabolic function of the liver in both cohorts over time.

### Highly multiplexed single-cell map of immune cells in non-tumoral liver tissue

Since no major differences were revealed by bulk transcriptome profiling between the two cohorts, we next sought to characterize the immune microenvironment at the protein level with single-cell resolution. Our goal was to profile immune cells to study their interactions and spatial distribution. To this end, we used the PhenoCycler-Fusion system for mIF staining (**Supplementary Figure S1**). We only included liver biopsy samples that had sufficient tissue and met our internal quality control criteria (see Materials and Methods). The analysis was performed on liver biopsy TMAs (n = 12) including a total of 29 patients (15 for the HCC and 14 for the control cohort) (**Figure 3A and Supplementary Figure S2A**). Again, clinical parameters, including serum values were comparable between both cohorts (**Supplementary Table 3**). Samples were imaged with a 30-marker antibody panel (**Figure 3B**, **Supplementary Figure S1** and **Supplementary Table 6**) that allowed phenotypic characterization of the main immune cell types (i.e., CD4+ and CD8+ T cells, B cells, macrophages, plasma cells, and granulocytes) and other parenchymal and non-parenchymal cells of the liver (i.e., hepatocytes, cholangiocytes, vessels and fibroblasts/myofibroblasts). In addition, our panel included functional markers (PD1, Tim3, Granzyme B, IFNG, CD38, Ki67) for further subcharacterization of T cells (**Figure 3B, Supplementary Figure S1**). Using this panel, we acquired a total of 58 whole slide liver biopsies. Image preprocessing and single-cell segmentation were performed using pipelines established for imaging mass cytometry (IMC)^17,18^ but compatible with mIF data (see Materials and Methods) (**Figure 3C-D**). After quality control 827,652 segmented cells were used for downstream analysis. No batch effects were observed with respect to cohorts, biopsies, or patient identity (**Supplementary Figure S2C).** Each segmented cell was mapped to its corresponding liver anatomical compartment - portal, lobular, or interface - using compartment masks, and the accuracy of these assignments was validated by visual inspection (**Supplementary Figure S2D)**.

**FIGURE 3.**
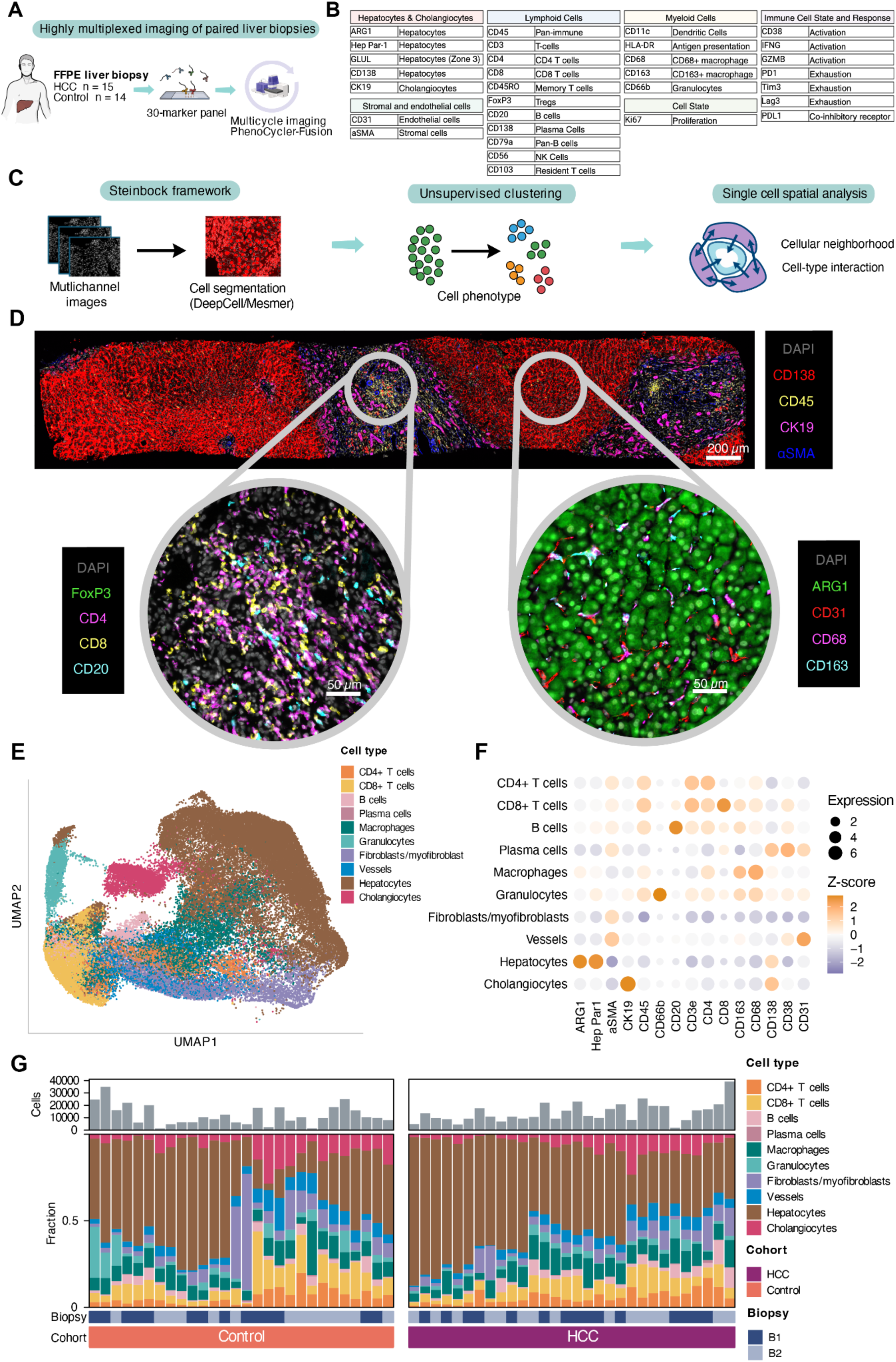
mIF imaging to generate a single-cell longitudinal map of cirrhotic liver tissue. **(A - C)** Schematic illustration of mIF performed on FFPE liver biopsy samples (A) from the HCC and the control cohort with a 30-plex antibody panel (B) and the respective analysis pipeline (C). **(D)** Representative mIF image illustrating staining quality of a whole slide at low (top) and high (bottom) magnification for the indicated markers (black box). **(E)** Cell-type UMAP of all annotated single cells colored by the 10 main cell phenotypes. **(F)** Bubble dot plot showing normalized expression of key lineage markers across the 10 main cell phenotypes; dot color encodes the marker-wise z-scored mean expression and dot size the mean arcsinh-transformed counts (Expression). **(G)** Stacked bar plots showing the fraction of each cell type per biopsy, ordered by hierarchical clustering (ward.D2) within each cohort and annotated with the total cell number, biopsy time point and cohort.

To define major cell phenotypes, we applied Louvain clustering^19^ on the expression data of key lineage markers (see Materials and Methods). We defined 10 distinct broad cell types (**Figure 3E-F, Supplementary Figure S2B**). These assigned single-cell phenotypes were visualized using a UMAP dimension reduction (**Figure 3E**). Epithelial cells were the most abundant cells and comprised hepatocytes (45.7%) and cholangiocytes (7.1%). These were followed by immune cells, such as CD4+ T cells (6.3%), CD8+ T cells (10.0%), macrophages (9.7%), B cells (3.7%), plasma cells (0.2%), granulocytes (4.5%), as well as fibroblasts/myofibroblasts (7.3%), and vessels (5.6%) (**Figure 3G**). The cell compositions were homogeneous between samples (**Figure 3G).**

In summary, we generated to the best of our knowledge the first-of-its-kind highly multiplexed single-cell map of non-tumoral cirrhotic liver tissue across time in a cohort of patients that did and did not develop HCC.

### Immune cell composition shows discrete changes in patients progressing to HCC

To conduct a longitudinal comparison of the immune landscapes in cirrhotic liver tissue that did and did not progress to HCC, we first assessed the broad immune cell types (CD4+ and CD8+ T cells, B cells, plasma cells, macrophages, granulocytes) across cohorts and time points. Frequencies and densities of these immune cell types were similar across time points within each cohort (**Supplementary Figure S3A-B).** A within-patient similarity test based on Aitchison distance (see Methods) showed that, in the control cohort, each patient’s B2 immune cell composition was more similar to their own B1 composition than to that of a permuted comparator. In contrast, this was not observed in the HCC cohort (**Supplementary Figure S3C).** Aitchison distance was higher in the HCC cohort than in the control cohort, although the difference was not statistically significant (**Supplementary Figure S3C**).

As there were no significant changes in the broader composition of immune cells between time points in both cohorts, we examined the immune cells in more detail. We subcharacterized CD4+ and CD8+ T cells by their functional state and assigned each T cell to single state markers it expressed (PD1, Granzyme B, Ki67, IFN-γ or Tim3) (see Methods); T cells expressing none of these markers were retained as CD4+ or CD8+ T cells without a defining functional marker profile. Within the CD8+ T cell compartment, we resolved Granzyme B-expressing cytotoxic T cells (CD8 GzmB+), IFN-γ–producing T cells (CD8 IFNG+), Tim3-expressing T cells (CD8 Tim3+), PD1-expressing T cells (CD8 PD1+), proliferating T cells (CD8 Ki67+), and CD8+ T cells without a defining functional marker profile. The CD4+ T cell compartment was resolved into the same five states alongside CD4+ T cells without a defining functional marker profile (**Figure 4A**). Macrophages, granulocytes, B cells and plasma cells were each kept as a single population (**Figure 4A**). Several state-defined subclusters were rare but all were confirmed by visual inspection, and each state gate was verified to correspond to high expression of the intended marker (**Figure 4A**). Next, we compared the abundance of these more granularly defined immune phenotypes across cohorts and time points. Differential abundance analysis between B2 and B1 within each cohort revealed a significant increase of CD8 GzmB+ and CD4 Tim3+ T cells at B2 in the control cohort (**Figure 4B**). In contrast, no subcluster reached significance in the HCC cohort (**Figure 4B**). When expressed as the within-patient change in the fraction of all cells, no subcluster changed significantly in either cohort (**Figure 4C**). These subclusters also showed consistent patterns when assessed by either relative fraction or density (**Supplementary Figure S4A–B**), with no statistically significant differences observed when combined.

**FIGURE 4.**
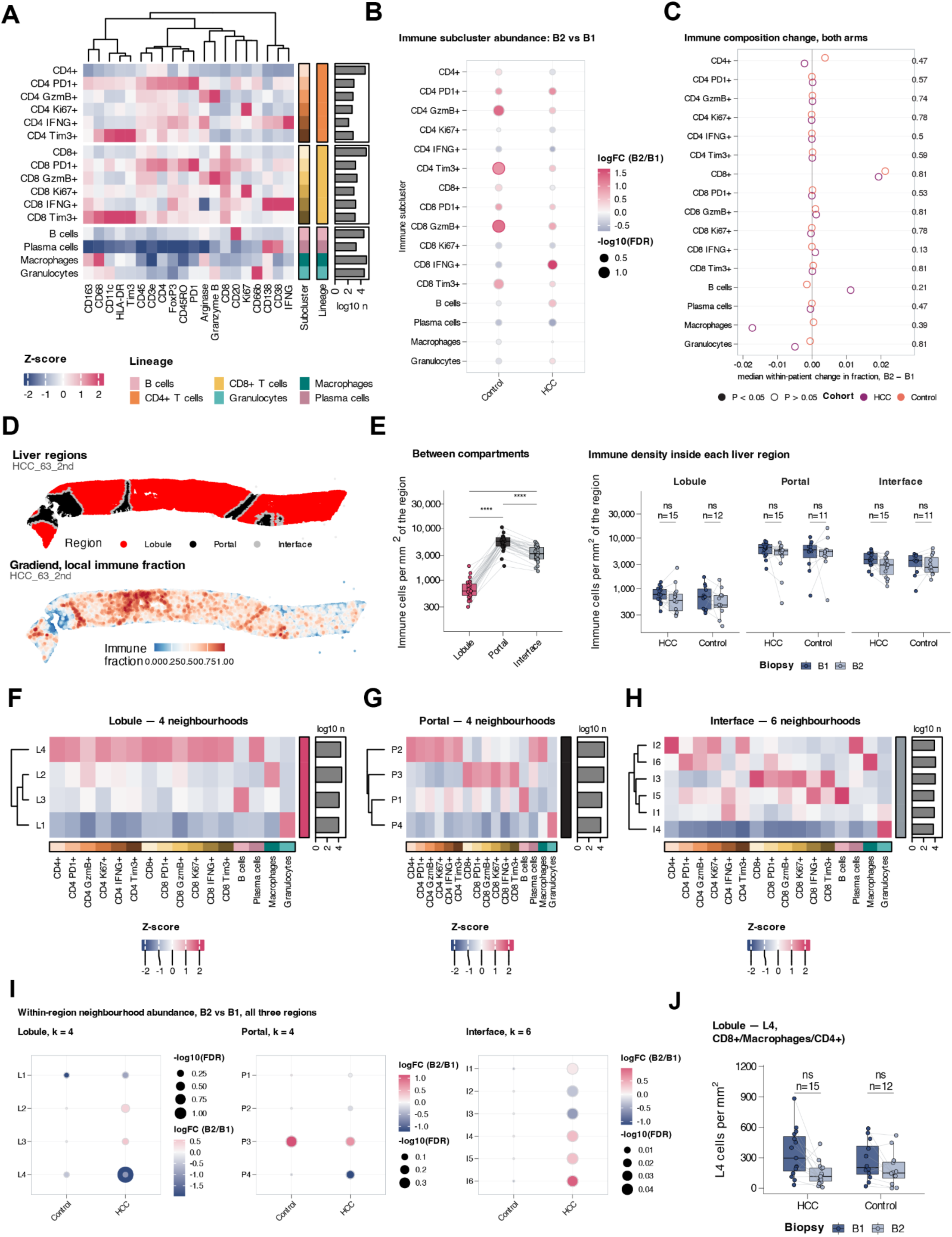
Longitudinal analysis of the detailed immune cell composition and of the immune neighborhoods of cirrhotic liver tissue with and without progression to HCC. **(A)** Heatmap of the mean expression of lineage and functional markers across the 16 immune subclusters, z-scored per marker and capped at ±2. Row annotations show the subcluster, its parent lineage, and the number of cells (log10). **(B)** Differential abundance of the immune subclusters between B2 and B1 within each cohort (edgeR quasi-likelihood F test on a paired design of patient plus time point). Dot color encodes the log fold change (logFC, B2/B1) and dot size the −log10(FDR); rings mark FDR < 0.1. **(C)** Dot plot of the immune subclusters showing the median within-patient change in the fraction of all cells (B2 − B1) in each cohort. Open symbols mark an uncorrected P < 0.05 of the paired Wilcoxon signed-rank test within an arm. **(D)** One representative biopsy colored by liver compartment (top) and by the fraction of each cell’s 20 nearest neighbors that are immune cells (bottom). **(E)** Boxplot, Left: immune cell density inside each liver compartment, compared between B1 and B2 within each cohort. Boxplot, Right: the same densities compared between compartments. Statistical test: Wilcoxon signed-rank test. Benjamini–Hochberg adjusted p-values. **(F-H)** Heatmap of cellular neighborhoods (CN) composition (four CN in the lobule, four CN in the portal tract and six CN in the interface; number chosen per compartment as described in Methods) obtained by refitting the neighborhood analysis inside the lobule (F), the portal tract (G) and the interface (H) on the 16 immune subclusters alone, z-scored per subcluster across the neighborhoods of that compartment and capped at ±2 **(I)** Differential abundance of these compartment-specific neighborhoods between B2 and B1 within each cohort, as in (**B**); Benjamini–Hochberg correction is applied, rings mark FDR < 0.1. **(J)** Boxplot of paired comparison of the density of L4, the lobular neighborhood identified in (**I**). In (**E**) and (**J**) each dot is one biopsy, lines connect the two biopsies of one patient, boxes show median and interquartile range, and brackets give the p value of the paired Wilcoxon signed-rank test (ns > 0.05; ∗p < 0.05) together with the number of complete patient pairs.

Next, we investigated the localization of these immune cells within the three main liver compartments: portal tract, lobule, and interface, which was defined as a 40 µm-wide zone expanding into the lobular and portal area by 20 µm each. As expected, immune cells were concentrated in the portal tracts and the interface, rather than being spread evenly throughout the parenchyma (**Figure 4D**). Density differed by almost an order of magnitude between the three compartments, with the highest density found in the portal tract, followed by the interface (**Figure 4E**, left). Immune density remained stable between the two biopsies in both cohorts across the liver compartments (**Figure 4E**, right). We then asked whether these immune cells were organized into recurrent local aggregates within the tissue, by defining cellular neighborhoods (CNs), which capture local enrichment of cell types.^20^ Seven CNs defined across the whole biopsy did not change between time points in either cohort (**Supplementary Figure S5A-D**). Because such a partition is affected by the large differences in immune density between the three compartments, we repeated the analysis within each compartment on the 16 immune subclusters alone (number of neighborhood approach; see Methods). This yielded four neighborhoods in the lobule, six in the interface and four in the portal tract (**Figure 4F-H**). Differential abundance of these neighborhoods specific for each compartment, identified a single significant change: L4, a neighborhood comprising CD8+ T cells (33.4% of its cells), CD4+ T cells (15.4%) and macrophages (29.3%), accounting for 28% of the total lobular immune cells, declined between the two biopsies in the HCC cohort, with no change in the control cohort (**Figure 4I).** On a density level, however, this neighborhood only showed a similar trend but did not reach statistical significance across both time points (**Figure 4J).**

Overall, immune cell abundance and immune neighborhoods remained largely stable over time.

### Progressive loss of immune cell colocalization and aggregation in liver lobules during HCC development

Next, we investigated whether cell-to-cell interactions between immune cell types differed over time in the two cohorts. To achieve this, we employed the L-function, a statistical method that quantifies the frequency with which two cell types are found in close proximity to each other, relative to what would be expected by chance.^21^ There were enough cells and images of five immune lineages (CD4+ T cells, CD8+ T cells, B cells, macrophages and granulocytes) to be fitted, resulting in ten pairs per compartment and cohort. Every measurable immune-cell pair showed co-localization above that expected by chance at every time point in both cohorts and all three compartments. However, the strength of co-localization decreased over time in the lobules of the HCC cohort and all 10 immune-cell pairs became less strongly co-localized between B1 and B2, with nine reaching a false discovery rate below 0.1 (**Figure 5A-B**). In contrast, no significant changes were detected in the portal tract and interface of the HCC cohort and in any compartment of the control cohort (**Figure 5A-C**). The B - CD8+ T cell pair was the most strongly affected in the lobules of the HCC cohort (**Figure 5B**). Direct comparison of the two cohorts on one scale confirmed that the lobular contraction is a feature of the HCC cohort (**Figure 5D**). The B - CD8+ T cell pair drawn in the tissue from one representative patient in each cohort illustrated this at a cellular resolution (**Figure 5E-F**).

**FIGURE 5.**
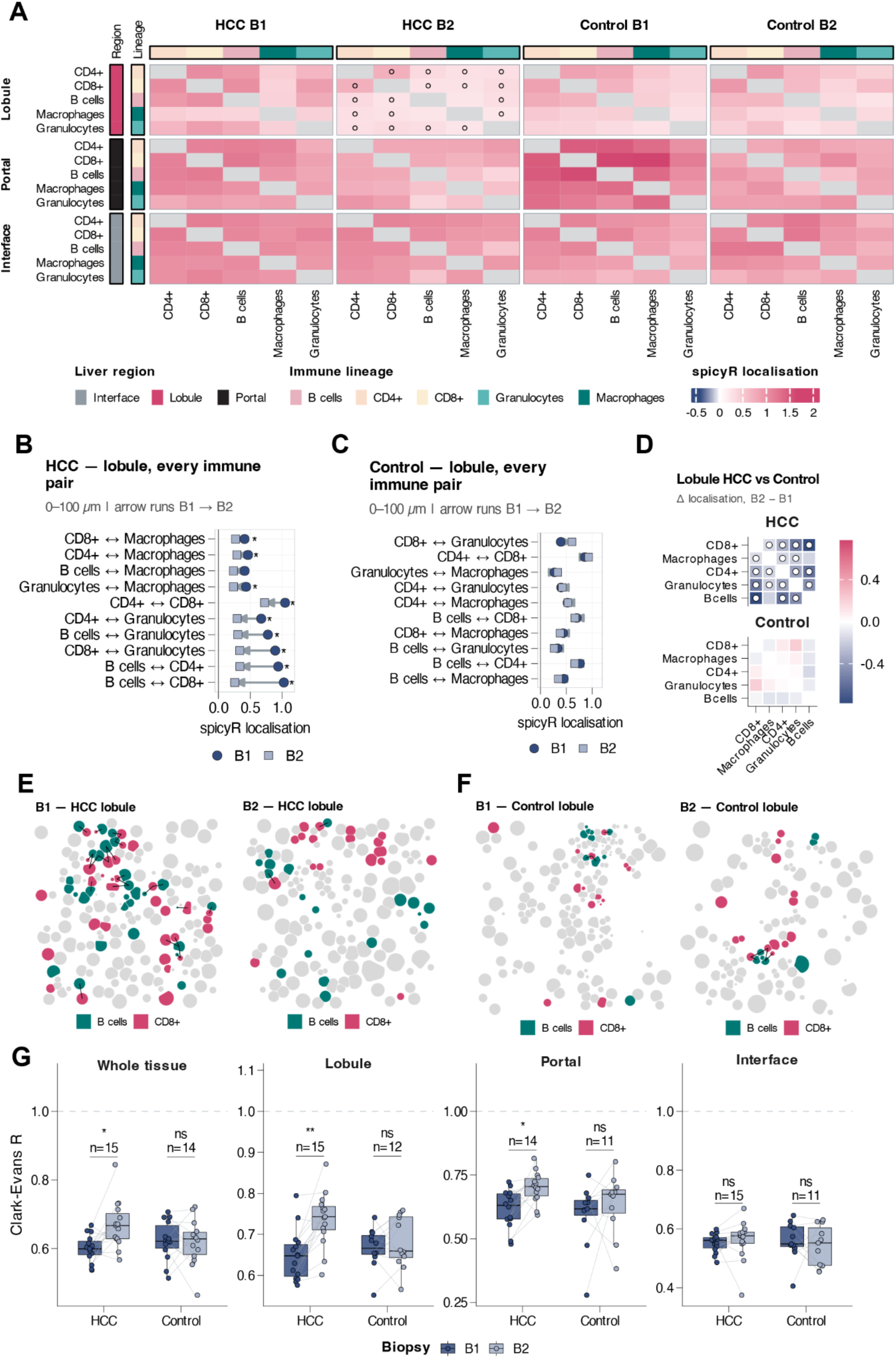
Longitudinal loss of immune cell co-localization and aggregation in the liver lobule of the HCC cohort. **(A)** Heatmap showing co-localization of every measurable pair of immune lineages, measured with the L-function as implemented in spicyR and evaluated over 0–100 µm, for each liver compartment (rows) and each cohort and biopsy time point (columns). Red indicates co-localization and blue separation; grey marks the self-pairs, which are not drawn. Rings on the B2 tile mark a pair whose change between B1 and B2 reaches a false discovery rate below 0.10; the ring belongs to the change and is therefore shown once per pair. **(B-C)** Dot plot of every immune pair of the liver lobule in the HCC (B) and the control (C) cohort, with the arrow running from B1 to B2 on a shared axis; asterisks mark pairs with a false discovery rate below 0.10 **(D)** Heatmap showing the change in lobular co-localization (B2 − B1) of each ordered pair in the two cohorts on one scale; the dots mark a false discovery rate below 0.10. **(E-F)** Dot plot showing one 320 µm field of the liver lobule at each time point, for one representative HCC patient (E) and one representative control patient (F), showing B cells and CD8+ T cells - the most strongly affected pair - together with the contacts between them. **(G)** Boxplots showing the Clark-Evans index of the pooled immune compartment across the entire biopsy and within each liver compartment. Values below 1 indicate aggregation, 1 a random distribution and values above 1 a regular distribution. Each dot is one biopsy, lines connect the two biopsies of one patient, boxes show median and interquartile range, and brackets give the Benjamini–Hochberg-adjusted p value of the paired Wilcoxon signed-rank test, corrected across the eight contrasts of the panel (ns: not significant; *p<0.05; **p<0.01), together with the number of complete patient pairs.

Given this observation, we next asked whether the entire immune compartment was being reorganized. For this, we calculated the Clark-Evans index of the pooled immune compartment. This index compares the observed distance between neighboring immune cells with the distance that would be expected if the same number of cells were placed randomly within the same tissue.

Immune cells were aggregated at both time points in both cohorts (index < 1 throughout). However, they became significantly less aggregated in the HCC cohort at B2, especially in the lobular but also portal compartment and the entire biopsy (**Figure 5G**). In contrast, no significant change was found in any area of the control cohort (**Figure 5G**). Finally, we evaluated cell-to-cell interactions using an interaction-count permutation approach,²² which suggested a broadly similar pattern in the lobular compartment, although the results were not statistically significant (**Supplementary Figure S6**).

Taken together, these analytical approaches consistently indicated reduced cell-to-cell co-localization and a progressive loss of immune aggregation over time in the HCC cohort, particularly in the lobular liver compartment. This pattern was absent in the control group and suggests that the disassembly of the immune microenvironment over time in the cirrhotic liver could contribute to SLD–HCC development.

### Longitudinal immune changes in a chronic viral hepatitis cohort

To determine whether these immune changes were specific to SLD, we applied the same paired design to a cohort with untreated or therapy-resistant chronic viral hepatitis (HBV, HCV or both) and high viral load at B1 and B2 (**Figure 6A**). As with the SLD cohort, global transcriptomic profiles did not separate by cohorts or time points (**Supplementary Figure S7A-C**). Paired differential expression and GSEA again indicated a progressive decline in basal liver metabolism in both cohorts (**Supplementary Figure S7D-E**). Furthermore, interferon-α and interferon-γ responses were only enriched at B1 in the HCC cohort (**Supplementary Figure S7D-E**).

**FIGURE 6.**
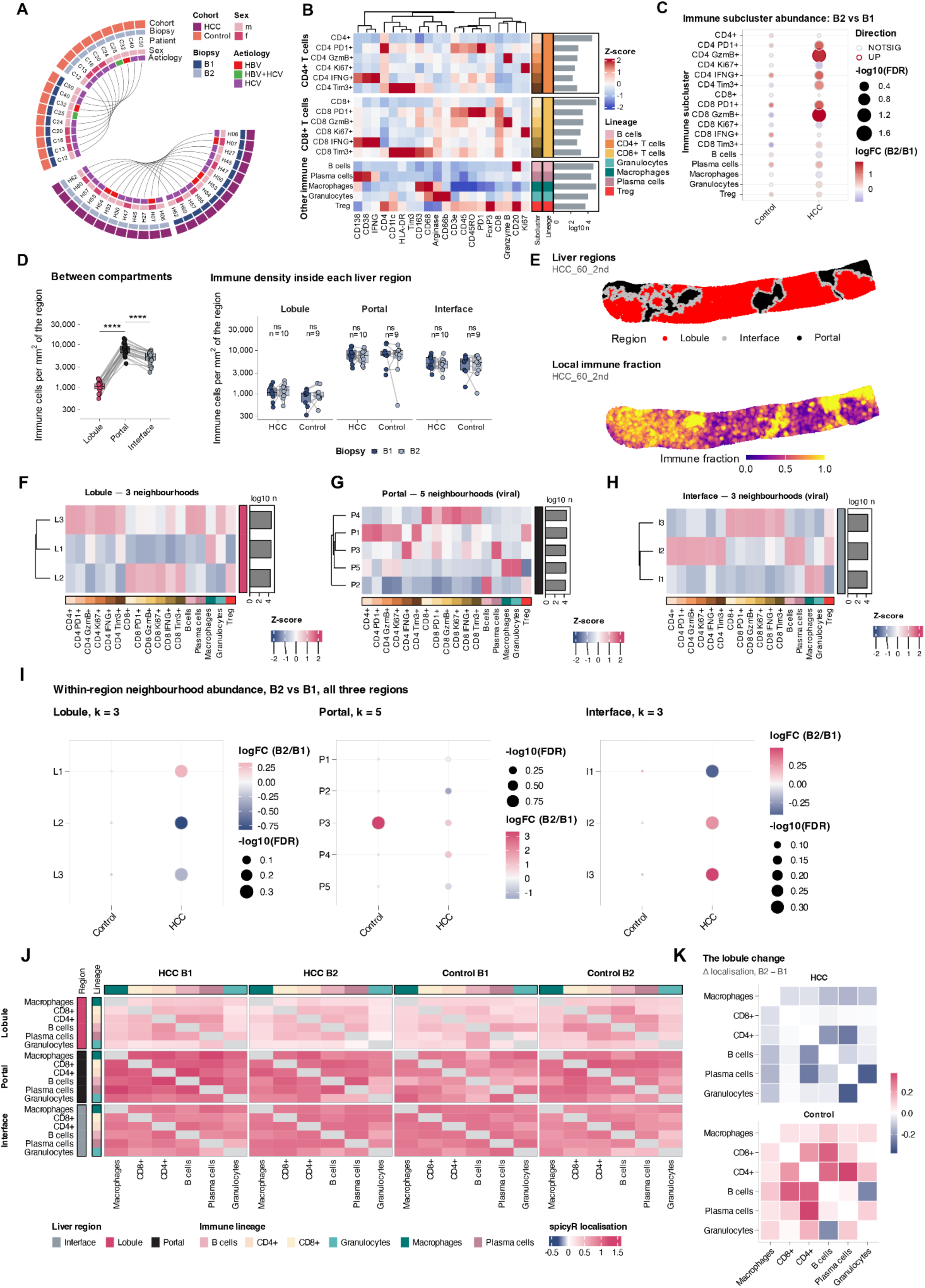
Longitudinal single-cell and spatial analysis of non-tumoral liver tissue in a chronic viral hepatitis cohort. **(A)** Circos plot with the overview of the chronic viral hepatitis cohort. Each patient contributes two sectors, one per biopsy (21 patients, 42 biopsies; 12 HCC and 9 control). **(B)** Heatmap of the mean expression of lineage and functional markers across the 17 immune subclusters, z-scored per marker and capped at ±2; row annotations show the subcluster, its parent lineage, the number of cells (log10), and the distribution across cohorts and biopsy time points. **(C)** Differential abundance of the immune subclusters between B2 and B1 within each cohort (edgeR quasi-likelihood F test on a paired design of patient plus time point; control n = 9, HCC n = 12 paired patients); dot color encodes the log fold change (logFC, B2/B1) and dot size the −log10(FDR); rings mark FDR < 0.1. **(D)** Boxplot, Left: immune cell density inside each liver compartment, compared between B1 and B2 within each cohort. Boxplot, Right: the same densities compared between compartments. Statistical test: Wilcoxon signed-rank test. Benjamini–Hochberg adjusted p-values. **(E)** One representative biopsy colored by liver compartment (top) and by the fraction of each cell’s 20 nearest neighbors that are immune cells (bottom). **(F–H)** Heatmap of the cellular neighborhoods composition obtained by refitting the neighborhood analysis inside the lobule (F, three neighborhoods), the portal tract (G, five) and the interface (H, three) on the immune subclusters alone; z-scored per subcluster across the neighborhoods of that compartment and capped at ±2. **(I)** Differential abundance of these neighborhoods between B2 and B1 within each cohort, as in (C), with Benjamini–Hochberg correction within compartment and cohort; rings mark FDR < 0.1. **(J)** Heatmap of co-localization of every measurable pair of immune lineages, measured with the L-function as implemented in spicyR and evaluated over 0–100 µm, for each liver compartment (rows) and each cohort and biopsy time point (columns). Red indicates co-localization and blue separation; grey marks the self-pairs, which are not drawn; every other pair was fitted. Rings on the B2 tile would mark a pair whose change between B1 and B2 reaches a false discovery rate below 0.10; no pair reached that threshold in any compartment or arm, so no ring is drawn. **(K)** Heatmap of the change in lobular co-localization (B2 − B1) of each ordered pair in the two cohorts; rows are the anchor and columns the partner population. No pair reached a false discovery rate below 0.10, so no significance dots are drawn.

We then applied the same multiplexing imaging analysis workflow to the viral cohort as we did to the SLD cohort. Paired biopsies were available for 21 patients (12 HCC and 9 control) (**Figure 6A**), providing 42 biopsies and 727,194 segmented cells for downstream analysis. In contrast to the SLD cohort, differential abundance analysis of broad and subtyped immune cells between B1 and B2, identified CD8 GzmB+ and CD4 GzmB+ T cells, which increased significantly in the HCC cohort (**Figure 6B-C**). However, as with the SLD cohort, no significant differences were observed in these clusters in terms of their relative fractions or combined densities (**Supplementary Figure S8A-B**). Similar to the SLD cohort, immune cell density remained stable within each compartment between the two biopsies (**Figure 6D-E**), with the highest concentrations observed in the portal and interface compartment (**Figure 6D-E**). Neighborhood analysis within each compartment detected no change in neighborhood abundance between the biopsies in either cohort (**Figure 6F-I**). Finally, we performed cell-to-cell point pattern analysis between immune cell types by applying the L-function as described above. We didn’t observe significant changes in cellular co-localization in either arm of the cohort (**Figure 6J**). However, there was a clear trend towards a lobular loss of co-localization, similar to the SLD cohort. All 15 lobular pairs decreased between B1 and B2 in the viral HCC cohort (median change −0.063). Conversely, 14 of 15 pairs even increased in the control cohort (median +0.1). No individual pair approached significance, so this describes a consistent direction rather than a significant change (**Figure 6K**). The Clark–Evans index of the pooled immune compartment likewise showed no significant differences (**Supplementary Figure S8C**).

## DISCUSSION

SLD-related HCC has become a global health concern, and a better mechanistic understanding of it is urgently needed. Given the importance of the inflammatory microenvironment in HCC development, longitudinal analyses are well-suited to tracking the cirrhotic liver over time. Single-cell technologies such as multiplex immunofluorescence resolve individual immune cells and their interactions at each time point. When applied to HCC, they have so far mainly addressed the microenvironment within tumors, or non-tumoral tissue in cross-sectional case-control designs.^10,23–26^ To our best knowledge, we present the first highly multiplexed, single-cell spatial atlas capturing longitudinal changes in the cirrhotic immune microenvironment of patients with SLD. We find that the spatial organization of immune cells, rather than their abundance, is what distinguishes the two cohorts over time.

Our results relate to previous murine and human studies of SLD-related HCC, but they locate the difference between the two cohorts in immune architecture rather than in immune composition. Earlier studies reported a loss of intrahepatic CD4+ T cells and an enrichment of regulatory T cells (Tregs) in patients developing HCC.^8,9,27^ Cytotoxic CD8+ T cells have long been recognized as crucial for the transition from steatosis to MASH and subsequent HCC development in murine models,^28^ and two seminal studies further emphasized the role of so-called autoaggressive CD8+PD1+CXCR6+ T cells in promoting SLD-related HCC.^6,7^ We did not reproduce these compositional changes. No immune subcluster changed significantly in the HCC cohort, and the increases we observed in Granzyme B- and Tim3-expressing T cells were confined to the control cohort.

Our analysis revealed a consistent loss of immune spatial organization over time in patients who developed SLD-related HCC. Immune cell-types co-localized less frequently and immune cell aggregation was lower than in the control cohort. Each co-localization was normalized for cell abundance. Therefore, the change was architectural rather than compositional, and was spatially concentrated in the lobule. Several non-exclusive mechanisms could account for this. First, aggregates may dissolve because of reduced chemokine signaling, leading to retained cell number but reduced co-localization. Second, immune cells may be drawn away by competing attractants, such as senescent cells or emerging malignant lesions, so that cells disperse toward these targets rather than remaining within existing aggregates. Third, the more pronounced pericellular fibrosis described in SLD patients who progress to HCC^29,30^ may physically disperse resident immune cells, and the disassembly of immune interaction niches may itself reflect a loss of coordinated immune surveillance in the cirrhotic microenvironment.

To assess whether this reorganization is specific to SLD, we applied the same paired design to an independent cohort with chronic viral hepatitis. In this cohort, the overall composition of the immune population also remained largely stable over time. However, discrete changes were observed: Granzyme B-expressing CD4+ and CD8+ T cells increased over time in the viral HCC cohort, which was not observed in the SLD-HCC cohort. In the viral cohort, lobular co-localization decreased for every immune pair analyzed in the HCC arm but for only one pair in the control arm. However, no pair reached significance, and neither immune aggregation nor the abundance of compartment-specific neighborhoods changed significantly. Therefore, a similar trend for loss of immune spatial organization was found in the viral HCC cohort, however, it did not show significance.

Our study has several limitations. First, longitudinally collected liver biopsies from distinct time points are rare, which limited the number of patients available. To isolate the mechanisms that promote HCC we focused on patients already suffering from severe fibrosis or cirrhosis and excluded those with less fibrosis. Second, despite the multiplexed nature of our analysis, certain subtypes of immune cells may have been missed by our 30-antibody panel. Finally, as our study involved retrospectively collected human samples, its nature was descriptive, investigating correlation rather than causation. Nevertheless, to our knowledge, this work is the first of its kind and provides a valuable resource for future research.

In conclusion, we conducted a longitudinal study of liver tissue in patients who developed SLD-HCC and characterized the phenotypic and spatial dynamics of the non-tumoral microenvironment. We identified cell–cell interaction patterns linked to HCC development in SLD patients. These insights advance our understanding of the pathophysiological mechanisms underlying SLD-related hepatocarcinogenesis.

## LIST OF ABBREVIATIONS

ALD: Alcohol-associated liver disease
ALT: Alanine aminotransferase
AST: Aspartate aminotransferase
B1: 1st biopsy
B2: 2nd biopsy
CN: Cellular neighborhood
DGE: Differential gene expression
FDR: False discovery rate
FFPE: Formalin-fixed and paraffin-embedded
GSEA: Gene set enrichment analysis
HCC: Hepatocellular carcinoma
MASH: Metabolic-dysfunction associated steatohepatitis
mIF: Multiplex Immunofluorescence
PCA: Principal component analysis
SLD: Steatotic liver disease
UMAP: Uniform manifold approximation and projection

## DATA AVAILABILITY STATEMENT

The imaging data and single-cell objects generated in this study will be deposited on Zenodo and the record DOI added to this preprint on deposition. All code that produced the results of this study will be available on GitHub at https://github.com/BodenmillerGroup

## STATEMENT OF ETHICS

The study was approved by the Ethics Commission of Northern Switzerland (EKNZ; study ID: PB_2018-00308, 310/12). All tissue samples were collected as part of the routine diagnostic workup and selected retrospectively. The study was conducted according to the Declaration of Helsinki (1975).

## Data Availability

As of the publication date, all the data from this study will be made available on Zenodo (https://zenodo.org). All code that produced the results of this study will be available on GitHub at https://github.com/BodenmillerGroup/Liverproject

## ACKNOWLEDGEMENT

We would like to thank Jan Schneeberger for his excellent technical assistance for the liver biopsy TMA preparation. We would like to thank the members of the Bodenmiller Lab.

## AUTHORS CONTRIBUTIONS

Conceptualization: MSM, BB; Methodology: MSM, BB; Clinical data and patient integration: SU, NB; Sample handling and processing: SU; Formal analysis: SH, SU, CZ; Resources: MSM, BB; Writing - original draft: SH, SU; Writing - review and editing: MSM, BB, NS, CZ, CB, MHH, CJR, JBA; Supervision: MSM, BB, NS; Project administration: MSM, BB; Funding Acquisition: MSM, BB

## SUPPLEMENTARY INFORMATION

Figures S1–S8

Tables S1–S8

## MATERIALS AND METHODS

### PATIENT COHORTS

#### Study design and patient selection

We searched the tissue archives at two Swiss Pathology Institutes, University Hospital of Basel and the Cantonal Hospital of St. Gallen, for formalin-fixed and paraffin-embedded (FFPE) liver tissue samples for a retrospective longitudinal study (**Figure 1A**). Our SLD-HCC cohort contained FFPE non-tumoral liver biopsy samples from HCC patients (n=20) at two consecutive time points: before HCC development, termed B1 (1st biopsy) and after HCC development, termed B2 (2nd biopsy). Only one B2 sample was a resection specimen, while the rest were fine-needle biopsy samples, taken several centimeters away from the tumor. Absence of a liver tumor at B1 or thereafter was confirmed by ultrasound, MRI or CT scan. For one patient no radiology was available at B1, but the absence of a liver tumor 11.2 years before was anticipated based on calculations assuming a tumor doubling time of 4.6 months to the final size of 4 cm at B2.^12,13^ Further, we established a control cohort (n=17) that included fine-needle liver biopsies from patients proven to be tumor-free by radiology examination with two paired liver biopsies (B1 and B2; **Figure 1A**, **Supplementary Table 1**). An additional cohort of patients with virus-associated HCC was also assembled (see **Supplementary Table 1**).

#### Clinical data collection

All patients included in the study were diagnosed based on clinical and morphological characteristics and according to the most recent classification with either alcohol-related liver disease (ALD), metabolic-dysfunction associated steatohepatitis (MASH) or metabolic dysfunction and alcohol-related liver disease (MetALD). Serological or PCR assays were conducted for exclusion of hepatitis viruses A, B, C, D, and E, Cytomegalovirus, and Epstein–Barr virus for the SLD-cohort (**Supplementary Table 1**).

#### Morphological evaluation of patient samples

Expert pathologists evaluated liver biopsies following established guidelines. Staging of fibrosis was performed using the METAVIR scoring.^14^

#### The chronic viral hepatitis comparison cohort

In addition to the SLD cohorts, a comparison cohort of patients with chronic viral hepatitis was assembled from the same tissue archives and analyzed with the same paired design.

## EXPERIMENTAL PROCEDURES

### BULK RNA SEQUENCING

#### Total RNA isolation from FFPE liver needle biopsy samples

Formalin-fixed, paraffin-embedded (FFPE) tissue sections of 25-30 μm thickness were obtained from each patient and deparaffinized using xylene. Total RNA and DNA were concurrently extracted employing the AllPrep DNA/RNA FFPE Kit (Qiagen, 80234), adhering to the manufacturer’s protocol. The final RNA concentrations were quantified using the Qubit RNA HS Assay Kit (ThermoFisher, Q32852) and Nanodrop 2000 (ThermoFisher).

#### Bulk RNA transcriptome profiling

Extracted RNAs were used for bulk RNA profiling with the HTG Transcriptome Panel (HTG Molecular Diagnostics). First, the samples and controls were randomized by HTG before the processing to reduce any potential intra-plate bias. Samples were handled following HTG EdgeSeq processing. Briefly, the nuclease protection probes (NPPs) were added to the lysed samples in the sample plate in excess amounts and hybridized to the target mRNA. Then S1 nuclease was added to digest non-hybridized RNA and excess NPPs, thus producing stoichiometric amounts of target mRNA NPP duplexes. After the S1 digestion was completed, the processed sample was transferred to the stop plate, and S1 digestion was terminated by adding a termination solution followed by heat denaturation of S1 enzyme. Each processed sample from the stop plate was used as a template for PCR reactions. The library was prepared by using a PCR with OneTaq (New England Biolabs) and EdgeSeq PCR tag primers (HTG Molecular Diagnostics). Next, the PCR clean-up procedures were performed with AMPure cleanup beads (Beckman Coulter). The library was then quantified with AccuClear fluorescent dye (Biotium) and a Molecular Devices SpectraMax plate reader. The sequencing was performed on the Illumina NextSeq 550 sequencer following the manufacturer’s recommendations but also included two HTG custom sequencing primers. The sequenced data was provided in FASTQ files format and aligned to the list of probes in the panel with the HTG EdgeSeq parser version 5.3.0.7148. The parsed data underwent post-sequencing quality control steps using the HTG Reveal software version 4.0.

### MULTIPLEX IMMUNOFLUORESCENCE IMAGING

#### Liver Biopsy Tissue Microarrays (TMA)

We reconstructed 12 TMAs by using the FFPE liver needle biopsy samples from HCC and control cohorts of both SLD and viral cohorts. We added two tonsil tissues in each TMA as a positive control for immune markers. To construct TMA blocks, each tissue block was melted by using a tissue embedding station and a maximum of 5 mm of tissue was cut from each biopsy sample. Then, B1 and B2 of the same patient were aligned next to each other in a metal base mold and re-embedded. Multiple samples from both HCC and control cohorts of SLD and viral cohorts were added to each TMA block to avoid a potential batch effect.

#### Antibody panel

An antibody panel was designed to target various cell types, such as different non-immune liver cells like hepatocytes (Arginase, Hep-Par, GLUL), cholangiocytes (CK19), endothelial cells (CD31), stromal cells (aSMA), T cells (CD45, CD3, CD4, CD8, CD45RO, FoxP3, CD103), B cells and plasma cells (CD20, CD79a, CD138), granulocytes (CD66b), dendritic cells (CD11c, HLA-DR), macrophages (CD68, CD163) and NK cells (CD56). In addition, cell state markers (PD1, PD-L1, LAG3, Tim3, Granzyme B, IFNG, CD38, Ki67) were added to define the activation/exhaustion state of immune cells. Markers with a low signal-to-noise ratio (CD103, CD79a, CD56, PD-L1, LAG3) were not included for further analysis. The PhenoCycler-Fusion mIF experiment design, the antibody clones and dilutions, and exposure times are shared in **Supplementary Figure S1** and **Supplementary Table 6**.

#### Multiplex Immunofluorescence (mIF) Staining with PhenoCycler-Fusion System

5-µm thick sections were obtained from each TMA, with two sections placed on the region indicated by the vendor on SuperFrost Plus Adhesion slides. Consequently, four slides contained two TMA sections, and one slide contained one section. The sections were stained according to the standard protocol of the PhenoCycler-Fusion system: The slides were deparaffinized in a dry oven at 60°C overnight and for 10 minutes in xylene, then rehydrated with a graded ethanol series (100%, 90%, 70%, 50%). For heat-induced epitope retrieval, slides were incubated in AR9 buffer (Akoya Biosciences, AR90001KT) for 20 minutes at 98°C under normal pressure in a laboratory-type microwave (Milestone, Histospro Rapid Microwave Histoprocessor). Slides were incubated in the hydration buffer for 4 minutes, in the staining buffer for 20 minutes and then incubated with the primary antibody cocktail for 3 hours at room temperature. The slides were fixed with 1.6% PFA for 10 minutes, 100% cold methanol for 5 minutes, and PhenoCycler fixative reagent for 20 minutes. The stained slides were stored in the storage buffer at 4°C until the flow cell assembly. The flow cell assembly and image acquisition were performed the following day. Images were acquired with the PhenoCycler-Fusion 2.0 Instrument in 16-bit format.

#### Data pre-processing and cell segmentation

The tile-stitched and background-subtracted preprocessed data was acquired in qptiff format from PhenoCycler-Fusion 2.0 software. The images were opened and inspected in QuPath version 0.5.1.^31^ A pixel classifier was trained based on the DAPI signal with QuPath’s default multiscale features to annotate each liver biopsy individually, and biopsies were exported separately from QuPath in tiff format. The biopsies with strong DAPI backgrounds were adjusted, and the blurred regions were cropped with FIJI.^32^ The rolling ball background subtraction algorithm was performed for each channel with a rolling ball radius of 10. Segmentation was subsequently performed using the DeepCell/Mesmer algorithm implemented within the Steinbock pipeline.^18^ The following channels were used for segmentation: DAPI as a nuclear marker together with CD138, CD45, aSMA as cytoplasmic/membranous markers. Marker expression was arcsinh-transformed before clustering.

#### Quality control

For the SLD cohort, a total of 58 whole-slide liver biopsies from 29 patients were acquired and segmented, yielding more than 800,000 cells. After quality control, 827,652 segmented cells were retained for downstream analysis.

For the viral cohort, a total of 42 whole-slide liver biopsies from 21 patients were acquired and segmented, yielding 727,194 cells for downstream analysis.

#### Broad cell phenotyping

The Louvain unsupervised clustering with Phenograph^19^ implemented in the RPhenograph package was performed using k-nearest neighbors (k=30). The broad cell types were annotated based on the expression of key lineage markers: CD8, CD3e, and CD45 for CD8+ T cells; CD4, CD3e, and CD45 for CD4+ T cells; CD20 for B cells; CD163, CD68 for macrophages; CD66b, CD45 for granulocytes; CD38 and CD138 for plasma cells; Arginase, Hep Par-1 and CD138 for hepatocytes; CK19 for cholangiocytes; CD31 and aSMA for vessels; aSMA for fibroblasts/stromal cells. Each cluster was visually validated using napari^33^ on the images. Unambiguous clusters were assigned to their corresponding phenotypes, while mixed clusters underwent iterative re-clustering. After multiple rounds of re-clustering any remaining mixed cell populations were labeled as mixed/unknown.

#### T-cell state gates and immune subclusters

CD4+ and CD8+ T cells were further resolved by functional state. Five state markers were gated independently: PD1, Granzyme B, Ki67, IFN-γ and Tim3. Each gate is a global top-1% cut on that marker across all cells (8,277 cells, 1.00% of 827,652, positive per marker), which corresponds to 1.3-2.9% of cells within the T-cell compartment. The five gates are not mutually exclusive, so an exclusive labeling was derived for all compositional analyses: a T cell positive for exactly one gate takes that label (for example CD4 PD1+), a T cell positive for none is labelled plainly CD4+ or CD8+, and a T cell positive for two or more gates is excluded from the analysis rather than pooled into a mixed class. Every retained T cell therefore carries exactly zero or one state, so the exclusive subcluster labels and the raw gate calls describe the same partition. Macrophages, granulocytes, B cells and plasma cells were each kept as a single population. This yields 16 immune subclusters: six CD4+ states (CD4+, CD4 PD1+, CD4 GzmB+, CD4 Ki67+, CD4 IFNG+, CD4 Tim3+), six CD8+ states defined the same way, and the four non-T immune populations. Every state gate was verified to correspond to high expression of the intended marker, and the rare subclusters were confirmed by visual inspection.

#### Mask generation and integration

A hepatic lobule mask and a portal mask were created based on Arginase and CD138 staining with default multiscale features of QuPath v0.5.1. The hepatic lobule mask expanded 20 µm towards the portal compartment, and the portal mask expanded 20 µm towards the hepatic lobule, creating a 40 µm-wide interface zone between the hepatic lobule and the portal compartment. The resulting three annotation masks (hepatic lobule, interface zone, portal) were integrated into a SingleCellExperiment object within the R environment.

### STATISTICAL ANALYSIS

#### Differential gene expression analysis

Mapped count data from RNA profiling were preprocessed and analyzed using the edgeR package (version 4.2.0) in R.^34^ A DGEList object was constructed from raw gene-level count data (cts). To reduce noise from low-abundance transcripts, genes with low expression were filtered out. To account for patient-specific effects due to paired sampling, a duplicate correlation model was applied using duplicateCorrelation() with patient ID as a blocking factor. Gene-wise linear modeling was then performed using voom-transformed values with empirical Bayes moderation via the lmFit() and eBayes() functions. Differential gene expression analysis was performed using the quasi-likelihood F-test (glmQLFit and glmQLFTest functions) implemented in the edgeR package. Genes with an FDR-adjusted p-value < 0.05 and an absolute log2-fold change ≥ 0.5 were considered significantly differentially expressed. Patient groups of interest (B1 versus B2 within control-cohort and B1 versus B2 within HCC-cohort) were compared.

#### Gene Set Enrichment Analysis

Gene set enrichment analysis (GSEA) was performed using the fgsea package in R (version 1.30.0). Gene ranking was based on the log2-fold change values derived from differential gene expression analysis. The fgsea algorithm employs a pre-ranked gene set enrichment approach to identify overrepresented pathways. For this analysis, gene sets were sourced from the Molecular Signatures Database (MSigDB), specifically utilizing the Hallmark pathways (H).^35^ Statistical significance was determined through 10,000 permutations, and the results were corrected for multiple comparisons using the Benjamini-Hochberg method. Gene sets with a false discovery rate (FDR)-adjusted p-value < 0.05 were considered statistically significant. Patient groups of interest (B1 versus B2 within control-cohort and B1 versus B2 within HCC-cohort) were compared.

#### Deconvolution of immune cell type using MCPcounter

Deconvolution of immune cell subsets was computed using MCPcounter.^15,16^ The relative abundance of immune cell subtypes (T cell, CD8+ T cell, B cell, NK cell, Macrophage-monocyte, myeloid dendritic cells, neutrophils, cytotoxicity score) and non-immune stromal populations (endothelial cells, cancer-associated fibroblasts) was derived for each sample using transcriptomic data. Normalized expression values were used as input. Subsequent downstream analyses focused on the immune cell population. B1 versus B2 in the HCC and control cohort were compared.

#### Immune cell density and the comparison between liver compartments

Immune cell density was computed per biopsy as the number of immune cells divided by the segmented tissue area of the relevant compartment in mm², and compared between B1 and B2 within each cohort with the paired Wilcoxon signed-rank test.

#### Pairwise differential abundance analysis

Differential abundance testing was used to determine whether significant proportional differences exist for cell types between B1 and B2 within the HCC and the control cohort. This testing is based on a negative binomial generalized linear model with quasi-likelihood functions as implemented in the edgeR R package (version 4.3.0).^34^ P values were corrected for multiple testing with the Benjamini-Hochberg method.^36^ Correction is applied within each declared family. For the broad immune cell types and for the 16 immune subclusters the family is the two cohorts fitted together, and significance is reported at FDR < 0.1; for the cellular neighborhoods the family is the twelve tests of one compartment, and significance is reported at FDR < 0.1. In parallel with differential abundance analysis, pairwise comparisons of immune cell proportions and densities were also performed.

#### Pairwise distance and phenotypic similarity calculations

Compositional data analysis principles were applied to assess pairwise similarities between B1 versus B2 within the HCC and the control cohort. The Aitchison distance^37^ was used to calculate the similarity of each patient’s liver tissue at both time points in both cohorts based on the proportional distribution of different immune cell types. The Aitchison distance, representing sample similarity, is derived by computing Euclidean distances after applying a centered log-ratio transformation to the abundance data. A pseudo-count of 1 was added to the frequency table to ensure numerical stability before converting frequencies to proportions. To assess statistical significance, permutation testing was performed by comparing the observed median distance within the cohort to a null distribution. For each permutation, patient labels in the proportion table were randomly reassigned, independently for samples at time points one (B1) and two (B2) within each cohort, and the median distance was recalculated. PERMANOVA^38^ (with 9999 permutations) was used to compare if the group centers based on centered log-ratio transformed abundances differ significantly from each other as applied in the vegan R package (version 2.7.6)^39^.

#### Cellular neighborhood analysis within the entire biopsy

Cellular neighborhoods (CNs) were defined as proposed by Schürch et al.^20^ and implemented in the imcRtools R package.^18^ A k-nearest-neighbor graph was built over the cell centroids of each biopsy with k = 20 (buildSpatialGraph, type = “knn”), and each cell was described by the composition of its 20 neighbors (aggregateNeighbors, proportions = TRUE). These neighbor-composition vectors were clustered by k-means (k = 7, nstart = 10). The number of neighborhoods was chosen from the within-cluster sum-of-squares.

#### Cellular neighborhoods refitted within each liver compartment

Because the three liver compartments differ by almost an order of magnitude in immune cell density, a partition computed across the whole biopsy is dominated by that difference. The analysis was therefore repeated separately within each compartment and on the 16 immune subclusters alone. A k-nearest-neighbor graph was rebuilt within the compartment over immune cells only (k = 20). The number of neighborhoods was chosen from the within-cluster sum-of-squares.

#### Cell-to-cell co-localization: the L-function

Cell-to-cell co-localization between pairs of cell types was assessed with the spicyR package.^21^ spicyR summarizes the spatial relationship of an ordered pair of cell types by the L-function, a variance-stabilized transformation of Ripley’s K-function, computed per image and then modeled across patients; a positive coefficient indicates co-localization and a negative coefficient indicates segregation. The L-function was evaluated over radii of 0-100 µm and models were fitted with condition = biopsy time point (B1 as the reference level, so that the coefficient is the within-patient B2 minus B1 change) and subject = patient, with image weighting enabled, so that the paired structure of the design is respected. The two cohorts were fitted separately: a three-way cohort by time by pair interaction inside one compartment has no power at this sample size. Fits were run across the whole biopsy and separately within the lobular, portal and interface compartment.

#### Clark-Evans index and dispersion measures

We assessed whether a cell population was clustered, randomly distributed, or regularly spaced within the tissue. Each cell was represented by its spatial position, and the analysis was performed using the spatstat package family. Because biopsies have irregular shapes, we defined the analysis area from the tissue itself rather than using a simple rectangle. We divided the tissue into 25 µm pixels, retained pixels containing tissue, filled small internal gaps, and slightly expanded the boundary so that every cell was included. The measure use was the Clark–Evans index (R). It compares the observed average distance between each cell and its nearest neighbour with the distance expected if the same number of cells were randomly distributed within the same tissue area. R < 1: cells are clustered; R = 1: cells are randomly distributed; R > 1: cells are more regularly spaced than expected by chance.

#### Permutation-based interaction counts

As a test of cell-to-cell interaction that does not rely on the L-function, the testInteractions approach proposed by Schapiro et al.^22^ and implemented in imcRtools was used.^18^ For each ordered pair of cell types, the observed mean number of interactions is compared with an empirical null distribution generated by permuting cell labels within an image (1,000 permutations for the primary analysis). The function returns the significance value (sigval) for each pair and image: +1 for significant co-localization, -1 for significant avoidance and 0 for no significant relationship. Per cohort and time point, the mean sigval across covered patients was summarized as a heatmap; pairs with no covered patients are shown in grey rather than as zero.

#### Data visualization

Cell type–annotated segmented images were generated using the cytomapper R package (version 1.2.0).^40^ Dimensionality reduction plots (UMAPs) were produced with dittoSeq (version 1.2.6).^41^ Additional visualizations were created using ggplot2 (version 3.3.7) and ComplexHeatmap (version 2.20.0).^42^ Schematic illustrations were designed with BioRender (https://biorender.com/).

#### Statistical analyses

The normality of numerical clinical parameters was assessed with visual (histograms, probability graphs) and analytical methods (Shapiro-Wilk test, skewness–kurtosis). For normally distributed variables, an independent two-sided t-test was conducted, whereas non-normally distributed variables were analyzed using the Mann-Whitney U test. Categorical variables were compared using Fisher’s exact test. The time variable - defined as the interval between the first and second biopsy - was modeled as a categorical factor (first versus second biopsy) rather than as a continuous variable within each cohort. Paired analyses were conducted using the Wilcoxon signed-rank test. To account for multiple hypothesis testing, we applied the Benjamini-Hochberg method to correct P values and the false discovery rates (FDR q-values). Statistical significance was determined using a p-value threshold of < 0.05 combined with a false discovery rate (FDR) q-value < 0.1 for multiplex imaging data, and a p-value < 0.05 combined with an FDR q-value < 0.05 for transcriptomic data and clinical parameters.

