## Supplementary Figures for "Spatiotemporal reorganization of the non-tumoral microenvironment is linked to steatotic liver disease-related hepatocellular carcinoma"


#### TABLE OF CONTENTS


1. Supplementary Figures S1–S8
2. Supplementary Tables 1–8 (supplied as separate files)

### 1. SUPPLEMENTARY FIGURES S1–S8

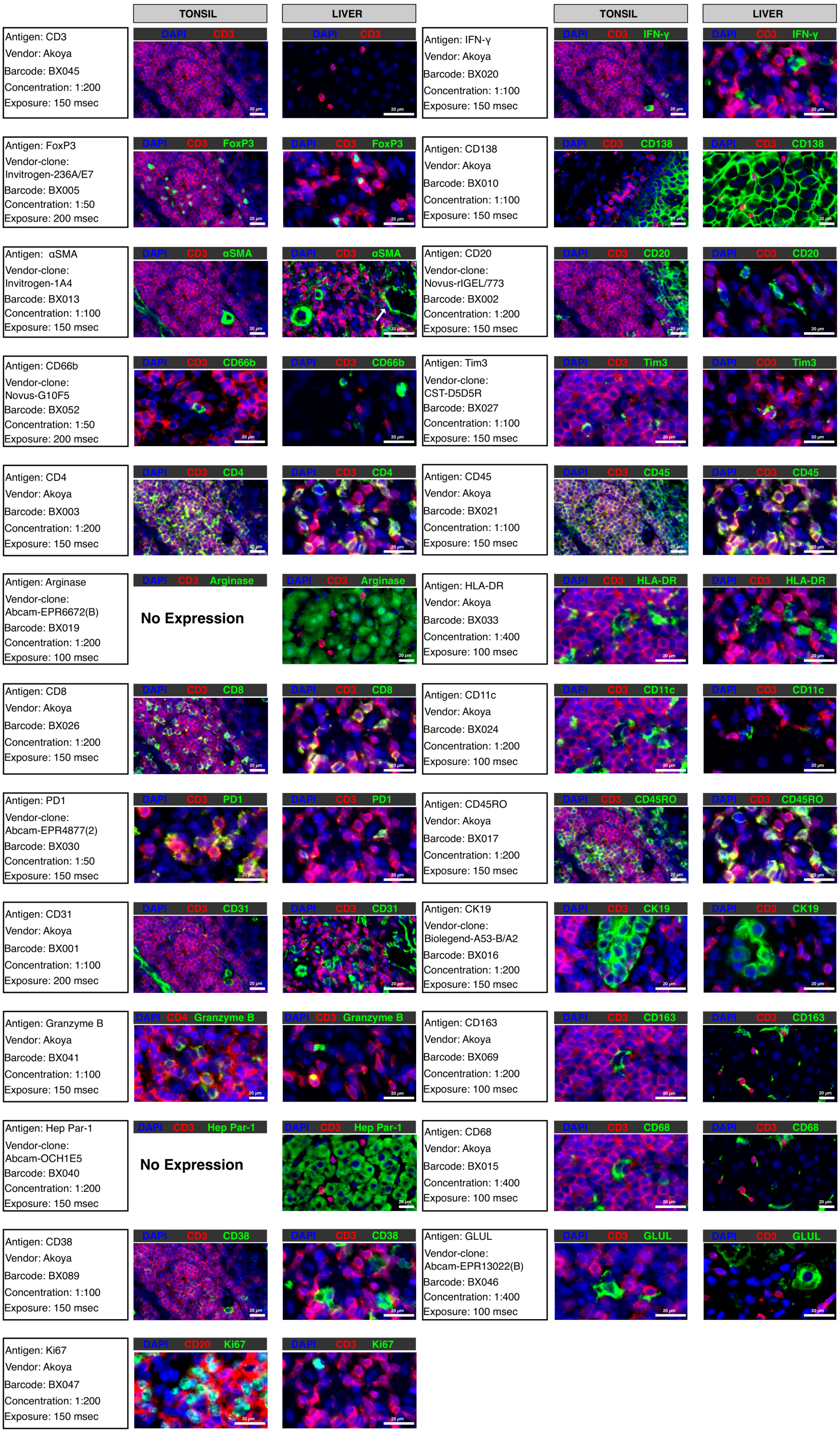



**Supplementary Figure S1. Antibody staining for the mIF panel on human tonsil and liver tissues.**

Representative images demonstrating immunofluorescent staining of selected antigens included in the PhenoCycler-Fusion mIF panel across tonsil (left column) and liver (right column) tissues. Antibodies were validated for specificity, signal intensity, and tissue compatibility. Each row shows staining for a given antigen (green), with DAPI (blue) used as a structural reference. Acquisition details including antibody clone, vendor, barcode, dilution, and exposure time are indicated for each antigen. The full panel is listed in Supplementary Table 6. Scale bar = 20 µm. No statistical test.

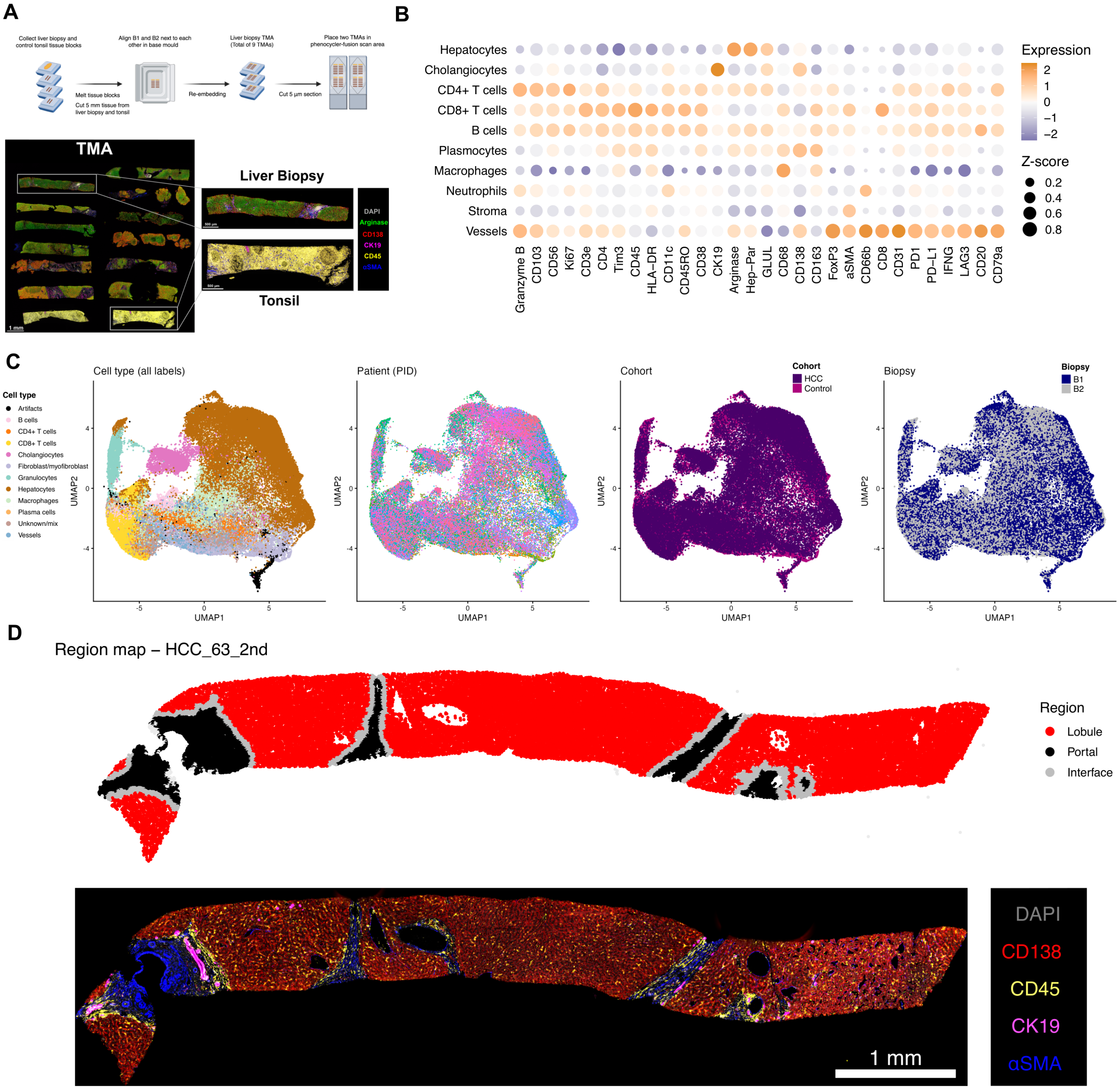



**Supplementary Figure S2. Analysis and quality of multiplexing data.**

**(A)** Liver Biopsy Tissue Microarrays (TMA) Preparation. Upper: Schematic representation of the liver biopsy TMA preparation procedure. Below: Whole-slide image of a liver biopsy TMA (left, scale bar = 1 mm) and a magnified view of a liver biopsy and tonsil sample (right, scale bar = 500 µm).

**(B)** Heatmap of mean expression of all 31 markers in each of the 10 broad phenotypes, z-scored down each marker across phenotypes.

**(C)** Uniform Manifold Approximation and Projection (UMAP) computed on arcsinh-transformed marker expression after Harmony batch correction, colored by cell type, patient identity, cohort, and biopsy time point.

**(D)** Upper: Liver compartment assignment for the most cell-rich biopsy, showing lobule, portal tract, interface, remaining liver and non-liver. Below: compartment assignments were validated by visual inspection against the tissue architecture.

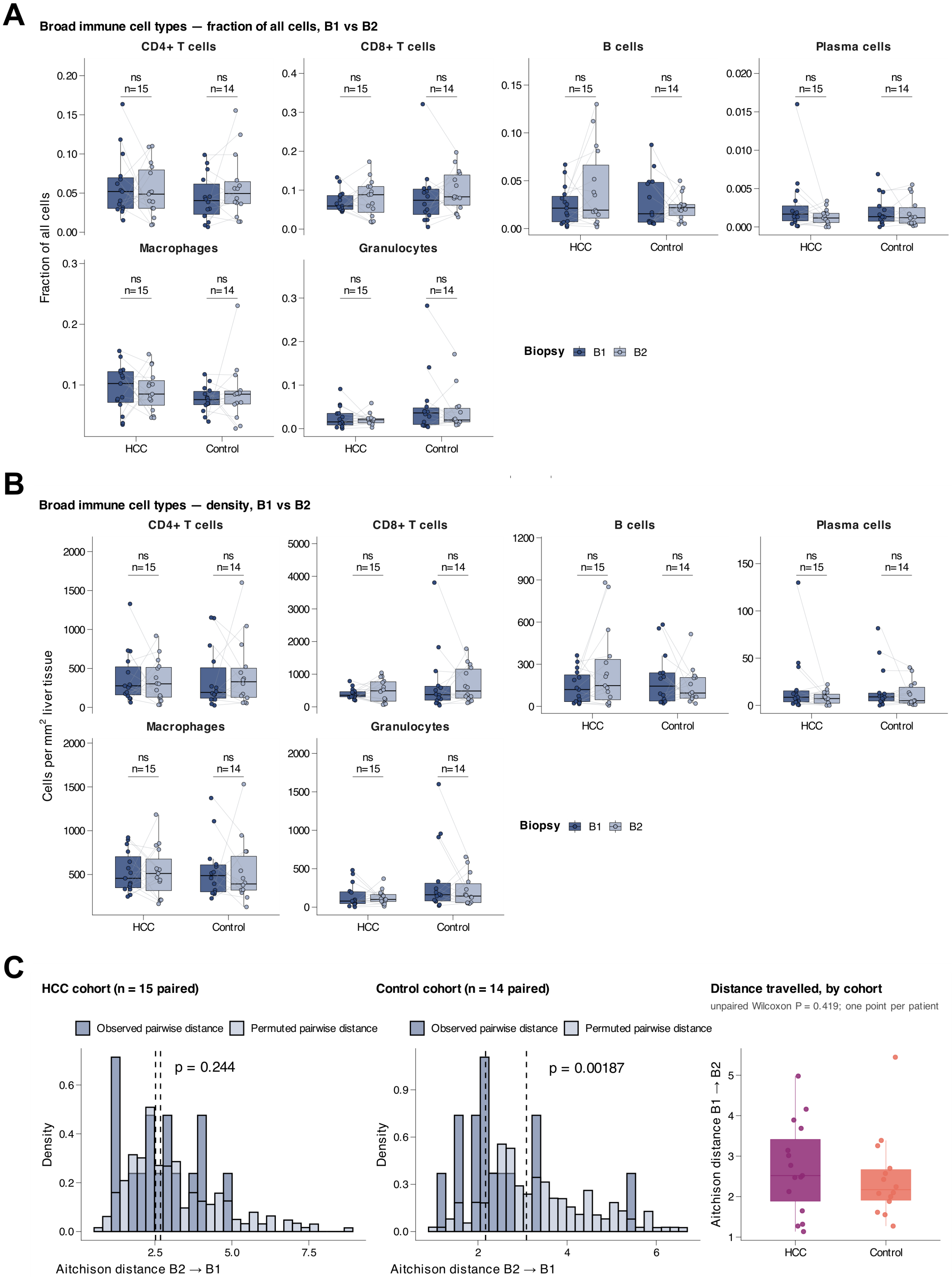


**Supplementary Figure S3. Longitudinal changes in the broad immune cell composition are minor in both cohorts.**

**(A)** Boxplots of paired comparison of the fraction of all cells for each of the six broad immune cell types between B1 and B2, within each cohort. Statistical test: Wilcoxon signed-rank test. Benjamini–Hochberg adjusted p-values.

**(B)** As in (A), for density (cells per $mm^2$ of segmented liver tissue).

**(C)** Aitchison distance between the paired biopsies of each patient, computed on centered log-ratio transformed broad immune compositions, shown for each cohort against a null distribution generated by permuting which B1 sample each B2 sample is compared with, together with the direct comparison between cohorts.

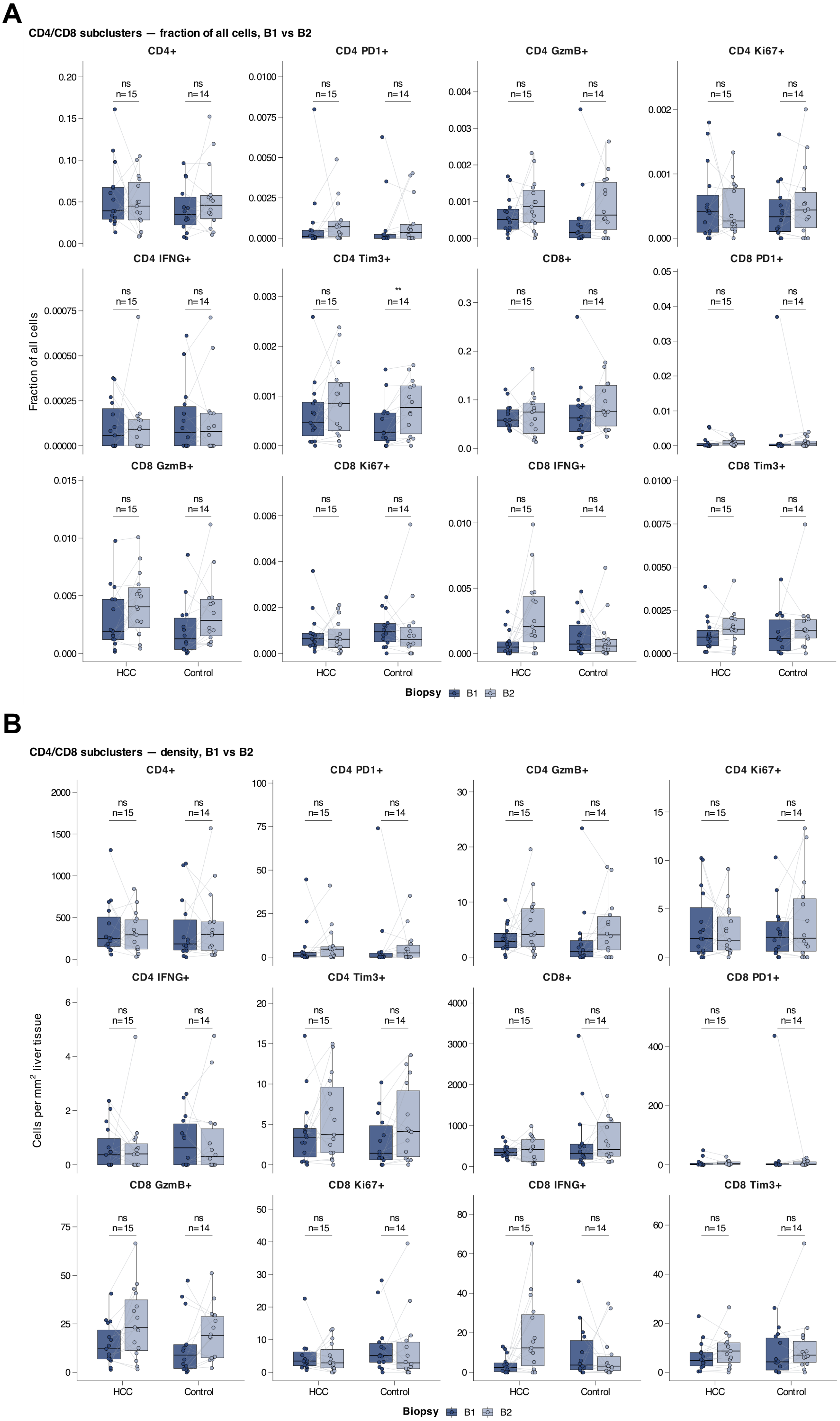


**Supplementary Figure S4. CD4/CD8 immune subclusters.**

**(A)** Boxplots showing the paired comparison of the fraction of all cells for each CD4/CD8 subcluster between B1 and B2, within each cohort. Statistical test: Wilcoxon signed-rank test. Benjamini–Hochberg adjusted p-values.

**(B)** As in (A), for density (cells per $mm^2$ of segmented liver tissue).

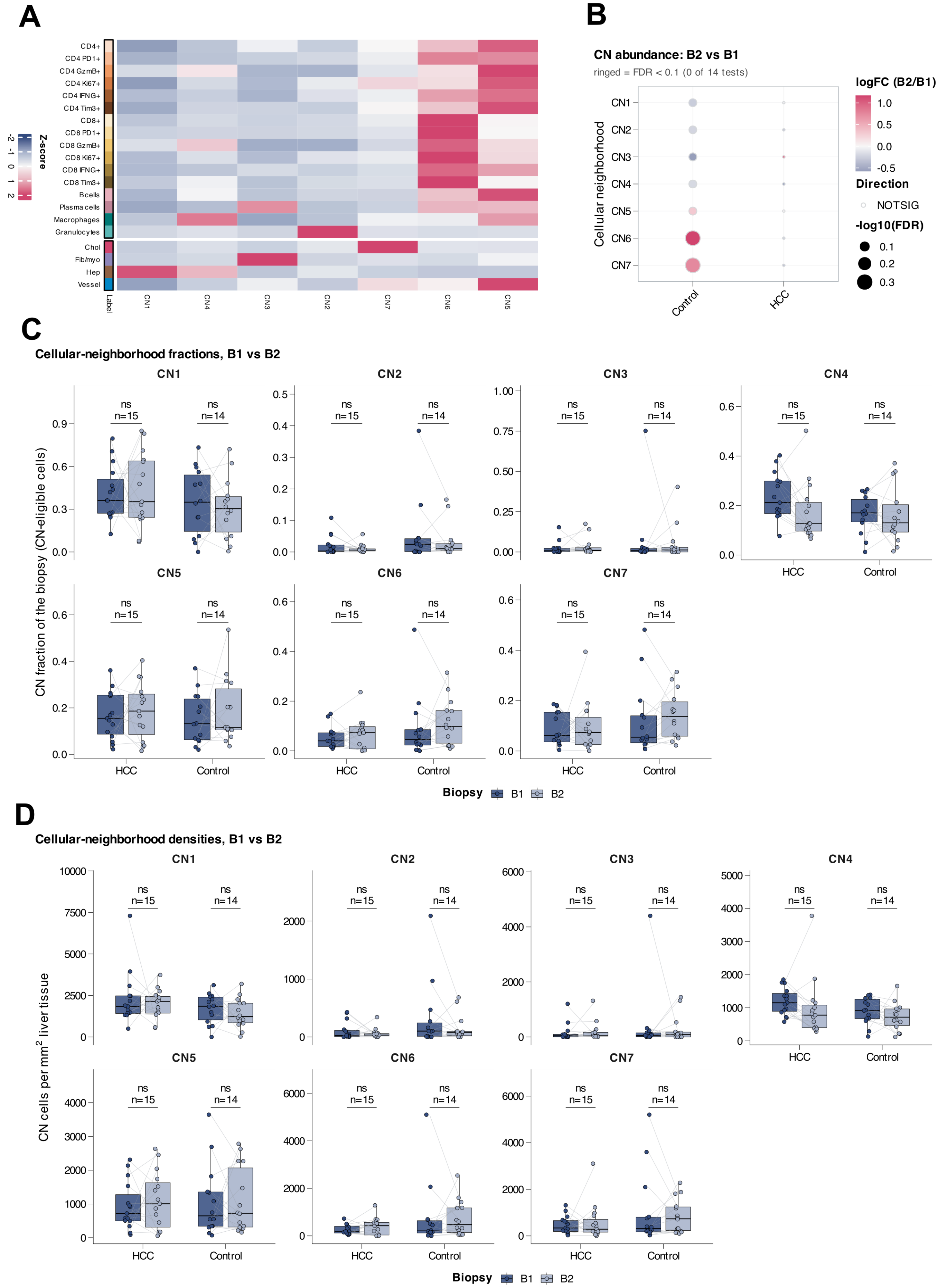



**Supplementary Figure S5. Whole-biopsy cellular neighborhoods.**

**(A)** Heatmap of composition of each CN in terms of the broad phenotypes, z-scored.

**(B)** Differential abundance of the seven CNs between B2 and B1 within each cohort (edgeR quasi-likelihood F test, paired design); 14 tests, none significant at FDR $< 0.1$.

**(C)** Boxplots showing the paired comparison of the fraction of CN-eligible cells assigned to each CN between B1 and B2, within each cohort. Statistical test: Wilcoxon signed-rank test. Benjamini–Hochberg adjusted p-values.

**(D)** As in (C), for density (cells per $mm^2$ of segmented liver tissue).

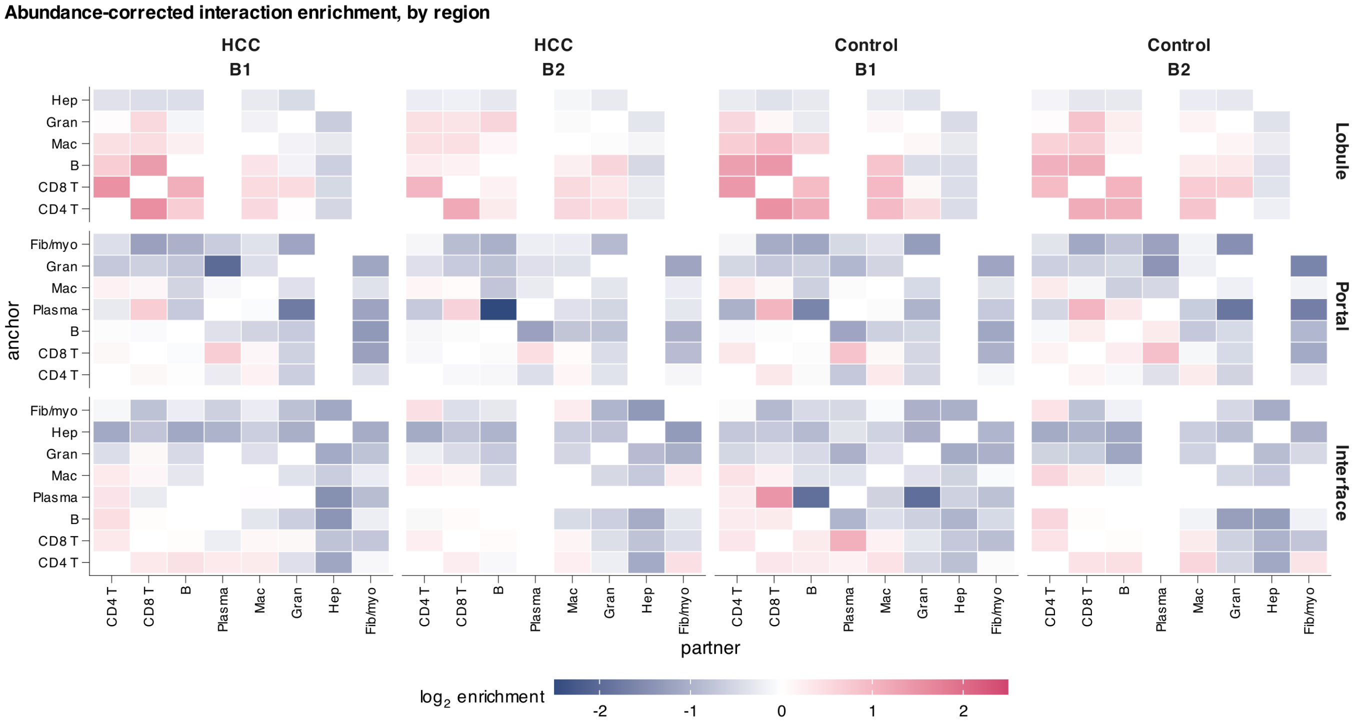


**Supplementary Figure S6. Interaction enrichment.**
Abundance-corrected interaction enrichment at broad phenotypic granularity, for each compartment, cohort and time point. Interactions were counted with the testInteractions approach implemented in imcRtools, against an empirical null generated by permuting cell labels within an image (1,000 permutations), and summarized per cohort and time point as the mean significance value across covered patients.

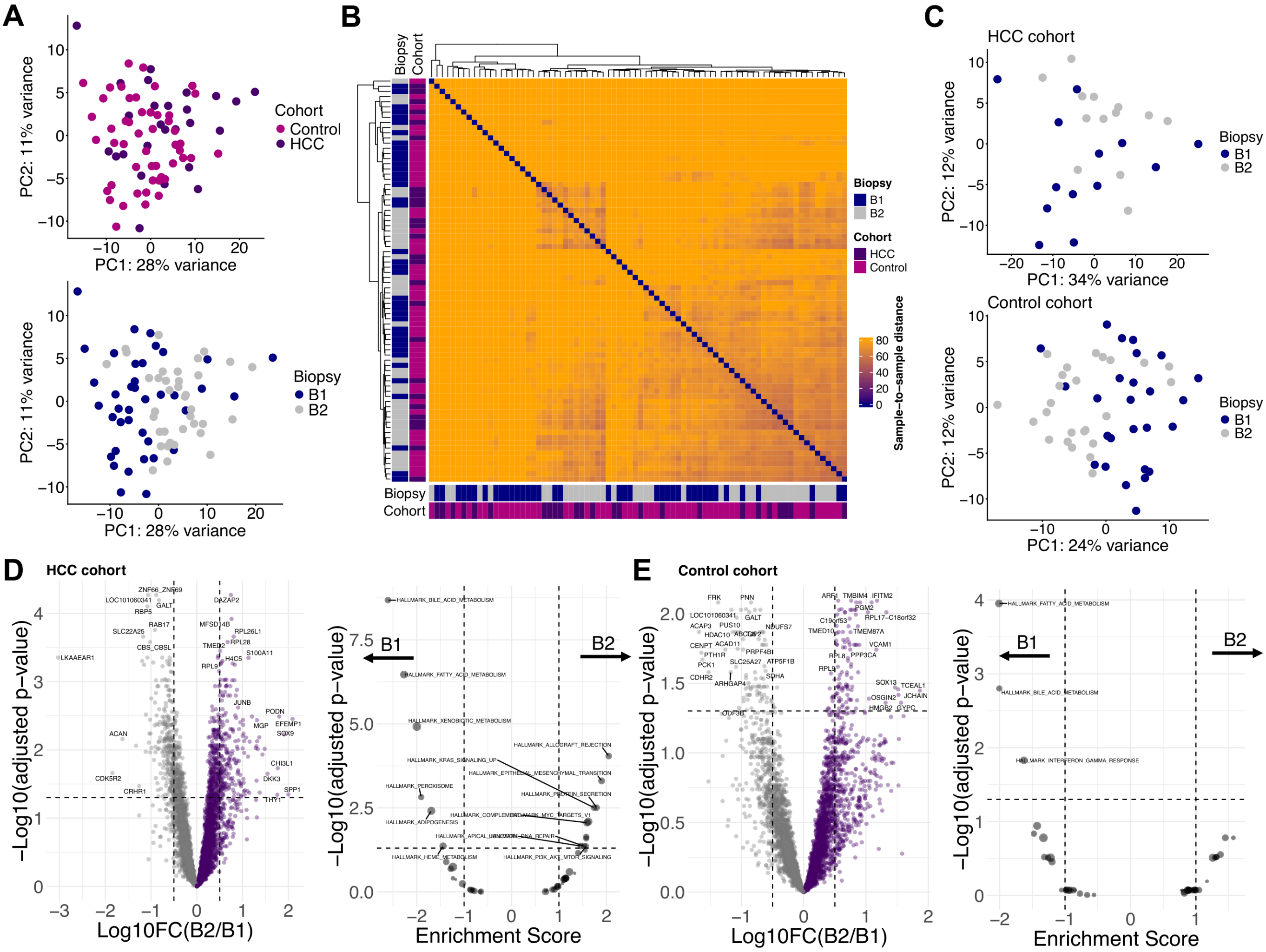


**Supplementary Figure S7. Bulk transcriptome of the chronic viral hepatitis cohort.**

**(A)** PCA of the transcriptome profiles, colored by cohort and by time point.

**(B)** Heatmap showing the sample-to-sample distances of the transcriptome profiles in both cohorts at both time points.

**(C)** PCA within each cohort: HCC and control.

**(D)** HCC cohort. Left, volcano plot of the paired differential expression between B2 and B1. x axis: log2 fold change (B2/B1); y axis: −log10 FDR. Right, gene set enrichment analysis (GSEA) of the 50 Hallmark gene sets, with genes ranked by the moderated t statistic of the contrast.

**(E)** As in (D), for the control cohort.

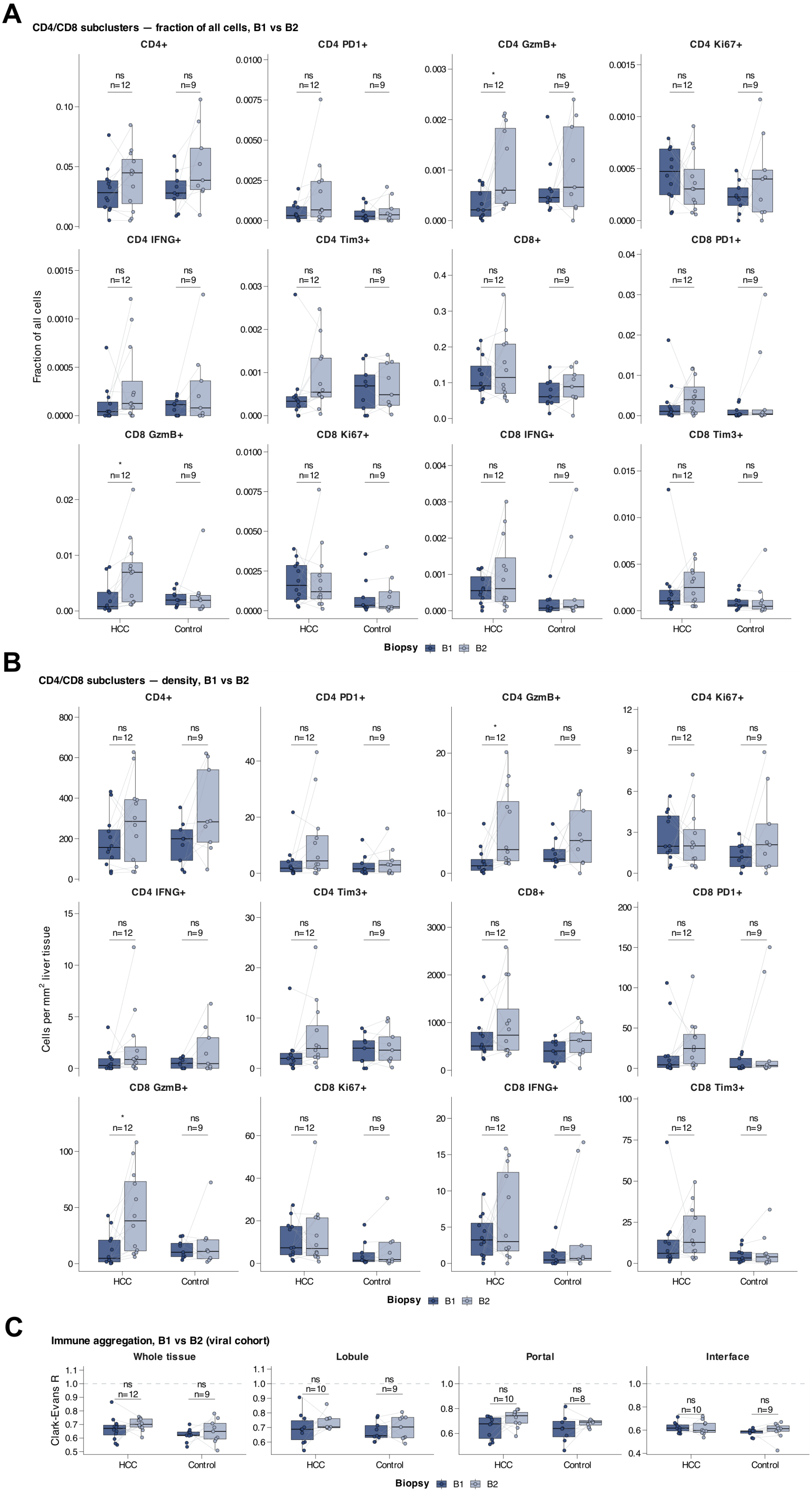

A
CD4/CD8 subclusters — fraction of all cells, B1 vs B2
Fraction of all cells
CD4+
0.00 0.05 0.10
ns n=12
ns n=9
CD4 PD1+
0.0000 0.0025 0.0050 0.0075 0.0100
ns n=12
ns n=9
CD4 GzmB+
0.000 0.001 0.002 0.003
* n=12
ns n=9
CD4 Ki67+
0.0000 0.0005 0.0010 0.0015
ns n=12
ns n=9
CD4 IFNG+
0.0000 0.0005 0.0010 0.0015
ns n=12
ns n=9
CD4 Tim3+
0.000 0.001 0.002 0.003
ns n=12
ns n=9
CD8+
0.0 0.1 0.2 0.3 0.4
ns n=12
ns n=9
CD8 PD1+
0.00 0.01 0.02 0.03 0.04
ns n=12
ns n=9
CD8 GzmB+
0.00 0.01 0.02
* n=12
ns n=9
HCC Control
CD8 Ki67+
0.0000 0.0025 0.0050 0.0075 0.0100
ns n=12
ns n=9
HCC Control
CD8 IFNG+
0.000 0.001 0.002 0.003 0.004
ns n=12
ns n=9
HCC Control
CD8 Tim3+
0.000 0.005 0.010 0.015
ns n=12
ns n=9
HCC Control
Biopsy B1 B2
B
CD4/CD8 subclusters — density, B1 vs B2
Cells per $mm^2$ liver tissue
CD4+
0 200 400 600 800
ns n=12
ns n=9
CD4 PD1+
0 20 40
ns n=12
ns n=9
CD4 GzmB+
0 10 20
* n=12
ns n=9
CD4 Ki67+
0 3 6 9 12
ns n=12
ns n=9
CD4 IFNG+
0 5 10 15
ns n=12
ns n=9
CD4 Tim3+
0 10 20 30
ns n=12
ns n=9
CD8+
0 1000 2000 3000
ns n=12
ns n=9
CD8 PD1+
0 50 100 150 200
ns n=12
ns n=9
CD8 GzmB+
0 50 100
* n=12
ns n=9
HCC Control
CD8 Ki67+
0 20 40 60
ns n=12
ns n=9
HCC Control
CD8 IFNG+
0 5 10 15 20
ns n=12
ns n=9
HCC Control
CD8 Tim3+
0 25 50 75 100
ns n=12
ns n=9
HCC Control
Biopsy B1 B2
C
Immune aggregation, B1 vs B2 (viral cohort)
Clark-Evans R
Whole tissue
0.5 0.6 0.7 0.8 0.9 1.0 1.1
ns n=12
ns n=9
HCC Control
Lobule
0.6 0.7 0.8 0.9 1.0 1.1
ns n=10
ns n=9
HCC Control
Portal
0.6 0.8 1.0
ns n=10
ns n=8
HCC Control
Interface
0.4 0.6 0.8 1.0
ns n=10
ns n=9
HCC Control
Biopsy B1 B2

**Supplementary Figure S8. CD4/CD8 immune subclusters and immune aggregation in the chronic viral hepatitis cohort.**

**(A)** Boxplot of the fraction of all cells for each of the 12 CD4/CD8 subclusters, compared between B1 and B2 within each cohort of the viral cohort. As Supplementary Figure S4A.

**(B)** As in (A), for density (cells per $mm^2$ of segmented liver tissue).

**(C)** Boxplots showing the Clark–Evans aggregation index R of the pooled immune cells, in the whole biopsy and in the lobule, portal tract and interface, compared between B1 and B2 within each cohort. $R < 1$ indicates aggregation. Statistical test: Wilcoxon signed-rank test. Benjamini–Hochberg adjusted p-values.

### 2. SUPPLEMENTARY TABLES 1–8

The supplementary tables are supplied as separate spreadsheet files.

**Supplementary Table 1.** Clinical characteristics of HCC and control patients.

**Supplementary Table 2.** Clinical values of all HCC and control patients included for whole transcriptome analysis.

**Supplementary Table 3.** Clinical values of all HCC and control patients included for PhenoCycler-Fusion immunofluorescence staining.

**Supplementary Table 4.** Genes differentially expressed between time points (B1 versus B2) in the HCC cohort.

**Supplementary Table 5.** Genes differentially expressed between time points (B1 versus B2) in the control cohort.

**Supplementary Table 6.** Antibody dilutions and exposure times for PhenoCycler-Fusion immunofluorescence staining.

**Supplementary Table 7.** Genes differentially expressed between time points (B1 versus B2) in the HCC cohort (viral etiology).

**Supplementary Table 8.** Genes differentially expressed between time points (B1 versus B2) in the control cohort (viral etiology).
